# Co-occurrence of COVID-19, influenza, and respiratory syncytial virus in the United States, 2022–2026

**DOI:** 10.64898/2026.11.30.26369320

**Authors:** Louis Yat Hin Chan, Sinead E. Morris, Alexia Couture, Xinmeng Zhao, Gordana Derado, Diba Khan, Phillip P. Salvatore, Benjamin J. Silk, Michael Sheppard, Lisa A. Grohskopf, Carrie Reed, Alicia Budd, Katie Reinhart, Daneisha Hawkins, Matthew Biggerstaff, Rebecca K. Borchering

## Abstract

**Background:** Respiratory virus activity in the United States commonly overlaps, and the statistical associations among these surveillance trends remain unclear. We characterized the co-occurrence of COVID-19, influenza, and respiratory syncytial virus (RSV) in the United States.

**Methods:** We analyzed weekly emergency department (ED) visit data with a discharge diagnosis of COVID-19, influenza, or RSV from the National Syndromic Surveillance Program (NSSP) from 2022 to 2026. Primary analyses focused on winter respiratory seasons (October–May). We used national and state-level lagged cross-correlations between disease-associated ED visits to characterize temporal and geographic variation. We then fitted Bayesian hierarchical generalized linear mixed models (GLMMs) and used Shapley-based decomposition of widely applicable information criterion (WAIC) improvement to quantify the relative contributions of week-to-week persistence of the same disease, persistence of geographic differences, shared seasonality and dependence on other diseases (as a metric for incremental predictive association across virus activities) in the best-fitting models.

**Results:** During the 2022–2023, 2023–2024, and 2024–2025 seasons, ED visits associated with RSV generally occurred earlier than ED visits associated with influenza and COVID-19 at the national level. Specifically, influenza lagged RSV by 3–5 weeks and COVID-19 lagged RSV by 1–7 weeks. COVID-19 timing relative to influenza varied. In the 2025– 2026 season, this pattern changed, with RSV lagging influenza by 1 week and COVID-19 by 3 weeks, while influenza and COVID-19 were closely synchronized. State-level analyses revealed substantial temporal and spatial heterogeneity, including regional clustering with opposing relative timing patterns (e.g., whether COVID-19 tended to precede influenza or vice-versa). Model decomposition suggested that weekly ED visit patterns for each disease were mainly explained by recent ED visits associated with the same disease (53.5%–77.2% of WAIC improvement), with additional influence from seasonal trends shared across states (19.0%–35.6% of WAIC improvement). In general, direct dependence across different diseases and persistent geographic differences across states contributed comparatively little, typically less than 10% of WAIC improvement.

**Conclusions:** Co-occurrence of COVID-19, influenza, and RSV showed substantial temporal and spatial heterogeneity. Model-based decomposition indicated that interactions among viruses contributed little to the observed surveillance trends.

## Introduction

Respiratory virus activity commonly overlaps within populations, generating increases in health care-seeking which may overwhelm local capacity. Monitoring these trends and understanding factors that influence surveillance trends have implications for related public health responses. In the United States, COVID-19, influenza, and respiratory syncytial virus (RSV) are major contributors to acute respiratory illness (ARI) and associated emergency department (ED) visits [1] [2] [3]. Before the COVID-19 pandemic, influenza and RSV showed recurring winter seasonality [4], with partially overlapping seasonal activity and RSV typically peaking earlier than influenza [5]. The emergence of COVID-19 and associated non-pharmaceutical interventions, behavioral changes, and shifts in surveillance practices substantially disrupted historical influenza and RSV seasonal patterns [6] [7] [8] [9]. COVID-19 has also shown increases in activity during summer periods.

The mechanisms underlying the observed patterns of co-occurrence of COVID-19, influenza, and RSV remain uncertain. Temporal and spatial associations between disease occurrence may arise from external drivers, such as temperature and humidity [10] [11]. Previous studies have discussed possible biological interactions such as viral interference or cross-immunity [12] [13]. These mechanisms can have different implications, for example shared drivers may generate synchronous increases across viruses, whereas interference or cross-protection may produce delayed or negative associations. Recent studies have examined post-pandemic timing and possible interactions between influenza and RSV [5] [14]. However, the joint dynamics of COVID-19, influenza, and RSV remain incompletely understood [15], particularly across different seasons and geographic areas [16]. For public health, an important question is whether activity of one virus provides meaningful information about current or upcoming activity of another. Distinguishing such dependence from other potential sources of variation, such as seasonality and geographic heterogeneity, may improve interpretation of overlapping epidemic waves and inform situational awareness and preparedness.

In this study, we analyzed co-occurrence patterns of COVID-19, influenza, and RSV in the United States from 2022 to 2026. Our objectives were to (1) characterize geographic variation in temporal synchrony and relative timing using lagged cross-correlation analyses and (2) quantify the relative incremental predictive contributions of cross-disease dependence, persistent geographic differences, shared seasonality, and persistence of the same disease (i.e., to what extent the disease occurrence in the previous week explains its current activity), using Bayesian hierarchical generalized linear mixed models (GLMMs). The former is a descriptive analysis of co-occurrence patterns, and the latter provides a framework to quantify the relative importance of different potential components underlying those patterns.

## Methods

### Data source

We analyzed retrospective weekly respiratory virus surveillance data from the National Syndromic Surveillance Program (NSSP) from October 2, 2022 to May 23, 2026 [17]. For a supplementary historical comparison before the COVID-19 pandemic, we also analyzed NSSP data from September 30, 2018, to May 2, 2020. NSSP collects electronic health record data from emergency department (ED) visits submitted by participating facilities. The outcome was the weekly percentage of ED visits with a discharge diagnosis of COVID-19, influenza, or RSV among all ED visits. Disease-associated ED visits were identified using NSSP Electronic Surveillance System for the Early Notification of Community-Based Epidemics (ESSENCE) definitions which are based on discharge diagnosis codes and clinical terms, including ICD-10-CM, ICD-9-CM, and SNOMED CT codes [18]. The NSSP ED data included facilities from all 50 states, the District of Columbia, and Guam. Due to incomplete weekly data, Wyoming and Vermont were excluded for the 2024–2025 season, and Missouri and Guam were excluded for all seasons. For this study, data were aggregated to state/jurisdiction and national levels.

We used National Respiratory and Enteric Virus Surveillance System (NREVSS) laboratory test positivity data from 2022–2026 to assess whether findings were consistent with an independent surveillance source (<u>Supplementary Materials</u>) [19]. Participating public health and clinical laboratories in all 50 states, the District of Columbia, Puerto Rico, and the United States Virgin Islands voluntarily reported weekly numbers of tests performed and positive results. NREVSS test positivity data represent the weekly percentage of reported diagnostic tests that were positive for each virus.

### Correlation analysis

We focused primarily on the winter respiratory season, defined as Morbidity and Mortality Weekly Report (MMWR) weeks 40–20, approximately October through May [20], when respiratory virus activity associated with COVID-19, influenza, and RSV typically overlaps. Analyses using full years (MMWR week 40–39) are provided in <u>Supplementary Materials</u>.

We estimated lagged cross-correlations for each disease pair within a season. Let *y*_*v,t*_ and *y*_*u,t*_ denote the ED visit percentages on week *t* for diseases *v* and *u* (where *v* ≠ *u*), respectively, at a particular location (either national or within a state/jurisdiction). respectively, at a particular location (either national or within a state/jurisdiction).

For each lag *τ* from -12 to +12 weeks, the lagged cross-correlation was calculated as

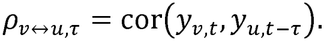

For each disease pair, we identified the lag with the largest Pearson correlation coefficient as the best-supported descriptive lag. Uncertainty was summarized as the 95% confidence intervals from a fixed-block time-series bootstrap with 1000 replicates, using 3-week blocks and joint resampling of the time series [21]. We also calculated the difference in observed peak weeks as an alternative measure of relative timing, where the peak week was defined as the week with the highest ED visit percentage.

### Decomposition of generalized linear mixed models (GLMMs)

For model decomposition, we fit Bayesian hierarchical generalized linear mixed models (GLMMs) to logit-transformed weekly disease-specific ED visit percentages. These models were used to separate observed ED visit patterns into several interpretable sources of variation: recent occurrence of the same disease, persistent geographic differences, seasonal trends shared across states/jurisdictions, and recent occurrence of the other diseases. We fitted separate models for each respiratory virus disease (COVID-19, influenza, and RSV) and season (analyses using full years are provided in Supplementary Materials).

Let *y*_*v,s,t*_ denote the weekly ED visit percentage associated with disease *v* in state/jurisdiction *s* and week *t*. As *y*_*v,s,t*_ is bounded between 0 and 1 (with 0’s replaced with a small value 10^−5^, see Figure S5), we assumed it followed a logit-normal distribution. Specifically, 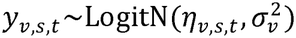, or equivalently,

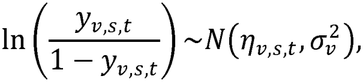

where *η*_*v,s,t*_ and 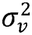 are the expected value and variance. The candidate linear predictors were constructed from combinations of model components, and the full combination was specified as

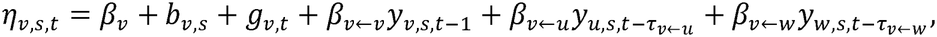

where *u* and *w* denote the two lagged diseases other than outcome disease *v*. The intercept *β*_*v*_ represents the average activity for disease *v*. The state/jurisdiction-specific random effect *b*_*v,s*_ represents persistent geographic differences in disease occurrence among states/jurisdictions. This random effect is modeled independently across states/jurisdictions and does not explicitly incorporate spatial dependence or adjacency relationships between neighboring states. The temporal random effect *g*_*v,t*_ represents a shared temporal structure common to all states/jurisdictions, meaning broad seasonal patterns that affect all states/jurisdictions similarly. The self-lagged term *β*_*v*←*v*_*y*_*v,s,t*−1_ represents persistence of the same disease from the previous week, meaning the extent to which activity of outcome disease *v* in the previous week *t* − 1 predicts its current week *t*. The cross-lagged terms 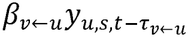 and 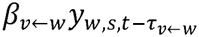 represent cross-disease dependence across different diseases, meaning associations between current occurrence of the outcome disease and recent occurrence of the other diseases. The subscripts (*τ*_*v*←*u*_ and *τ*_*v*←*w*_) represent the number of weeks separating activity, i.e., temporal lags between diseases.

We evaluated all combinations of the five components: persistent geographic difference *b*_*v,s*_, shared temporal structure *g*_*v,t*_, persistence of the same disease *β*_*v*←*v*_*y*_*v,s,t*−1_, and two cross-disease dependence terms 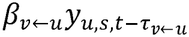 and 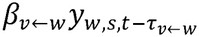. For each cross-disease dependence term, we evaluated lags (*τ*_*v*←*u*_ and *τ*_*v*←*w*_) from 1 to 12 weeks.

We implemented the Bayesian hierarchical GLMMs using integrated nested Laplace approximation (INLA) [22]. We used the default prior distributions implemented in INLA. Model fit was compared using the widely applicable information criterion (WAIC), also referred to as the Watanabe-Akaike information criterion [23], as an estimate of out-of-sample predictive performance that balances model fit and effective model complexity. To select the best-fitting model for decomposition, we first identified the models with WAIC values within 2 units of the lowest WAIC across all models. Since these models had similar predictive performance, we then selected the model with the lowest effective number of parameters as the most parsimonious model [24].

To quantify the relative contributions of each possible model component, we used a Shapley-based decomposition of WAIC improvements [25]. For each component, we averaged the WAIC improvement in model fit obtained by adding that component across all possible orders of component inclusion. The relative contributions were then expressed as percentages of the total WAIC improvement. Additional details are provided in the Supplementary Materials.

## Results

### Co-occurrence patterns at the national level

Across the four winter respiratory seasons, the peak weekly percentage of ED visits with a discharge diagnosis of COVID-19, influenza, or RSV ranged from 1.0–3.7%, 5.8– 8.6%, and 0.7–1.2%, respectively (Figure 1). During the 2022–2023, 2023–2024, and 2024–2025 seasons, the RSV peak occurred before the influenza and COVID-19 peaks. This pattern reversed in the 2025–2026 season, when the RSV peak occurred after both influenza and COVID-19 (Table 1). The relative timing of COVID-19 and influenza peaks also varied across seasons.

**Table 1.** Pairwise differences in national peak timing for the weekly percentage of emergency department (ED) visits associated with COVID-19, influenza, or RSV during the 2022–2023, 2023–2024, 2024–2025, and 2025–2026 seasons, from the National Syndromic Surveillance Program (NSSP). Peak dates indicate the end date of the MMWR week with maximum percentage for each disease within each season. Positive differences indicate that the first disease lagged, i.e., peaked later, whereas negative differences indicate that the first disease led, i.e., peaked earlier.

| **Season** | **Peak week (end date)** |  |  | **Difference, weeks** |  |  |
|  | COVID-19 | Influenza | RSV | COVID-19/Influenza | COVID-19/RSV | Influenza/RSV |
|---|---|---|---|---|---|---|
| **2022–2023** | Week 51 (December 24, 2022) | Week 49 (December 10, 2022) | Week 45 (November 12, 2022) | +2 | +6 | +4 |
| **2023–2024** | Week 52 (December 30, 2023) | Week 52 (December 30, 2023) | Week 49 (December 9, 2023) | 0 | +3 | +3 |
| **2024–2025** | Week 2 (January 11, 2025) | Week 5 (February 1, 2025) | Week 52 (December 28, 2024) | −3 | +2 | +5 |
| **2025–2026** | Week 53 (January 3, 2026) | Week 52 (December 27, 2025) | Week 7 (February 21, 2026) | +1 | -7 | -8 |

**Figure 1.**
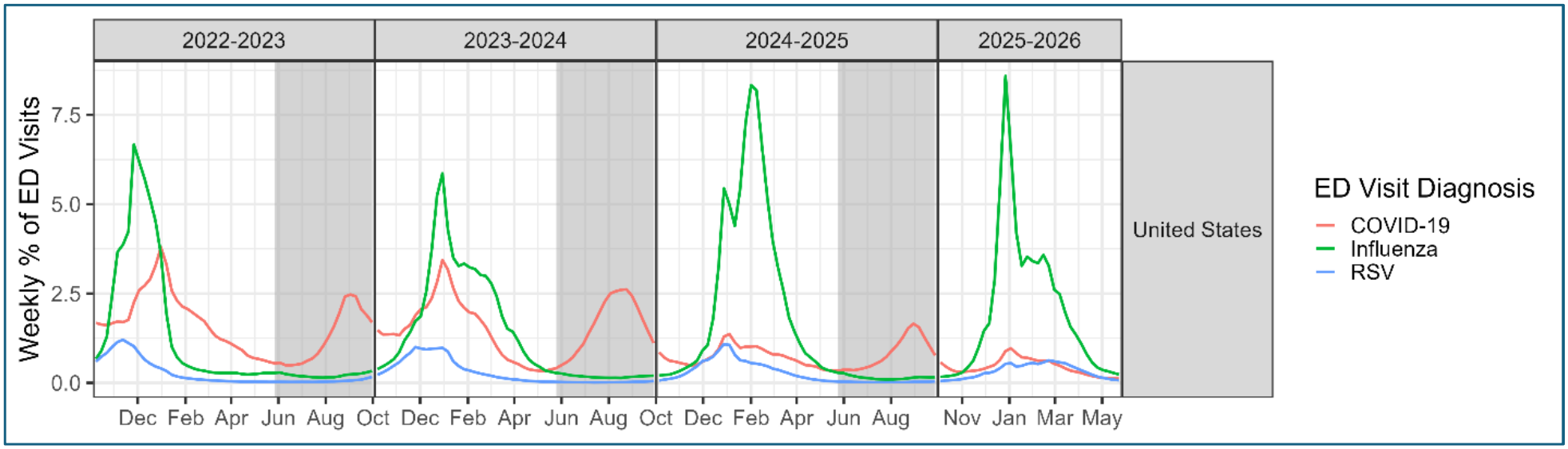
Weekly percentage of emergency department (ED) visits associated with COVID-19, influenza, or RSV at the national level, from the National Syndromic Surveillance Program (NSSP). Winter respiratory seasons (white background) were defined as MMWR weeks 40–20, approximately October through May.

In the cross-correlation analyses, the largest Pearson correlation coefficients were greater than 0.7 for all disease pairs and seasons, with 95% bootstrap confidence intervals (CIs) above zero (Figure 2 and Figure S4). The high values of coefficients suggest strong shared seasonality in national ED visit patterns for the three diseases, although the selected lags with largest coefficients differed across disease pairs and seasons. For influenza and RSV, the largest correlation occurred when influenza lagged RSV by 3–5 weeks in the 2022–2023, 2023–2024, and 2024–2025 seasons. Supplementary analyses showed a similar pattern in the 2018–2019 and 2019–2020 seasons, with the largest correlation occurring when influenza lagged RSV by 6 and 4 weeks, respectively. For COVID-19 and RSV, the largest correlation occurred when COVID-19 lagged RSV by 1–7 weeks. In the 2025–2026 season, the largest correlation occurred when RSV lagged influenza by 1 week and COVID-19 by 3 weeks. For COVID-19 and influenza, the largest correlation occurred when COVID-19 lagged influenza by 0–4 weeks across the four seasons. These lags were broadly consistent with differences in observed peak weeks (Table 1).

**Figure 2.**
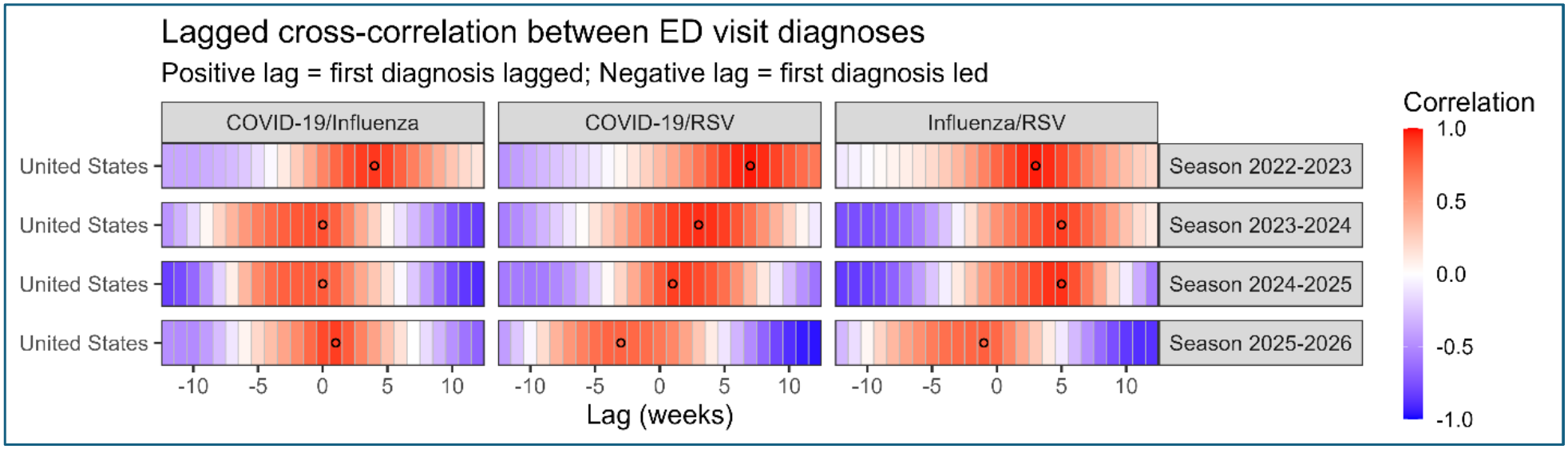
National lagged cross-correlations between weekly percentage of emergency department (ED) visits associated with each disease pair by season, from the National Syndromic Surveillance Program (NSSP). Positive lags indicate that the first disease lagged the second disease, whereas negative lags indicate that the first disease led the second disease. Open black circles indicate the lag with the largest Pearson correlation coefficient.

### State-level temporal and spatial heterogeneity

The state-level cross-correlation analyses revealed substantial temporal and spatial heterogeneity (Figure S6 and Table S1). The lags corresponding to the largest correlation coefficients varied across states/jurisdictions, indicating that national summaries obscured jurisdictional differences in relative timing.

For influenza and RSV, the largest correlations generally occurred when influenza lagged RSV by a median of 3 weeks in the 2022–2023 season and 5 weeks in both the 2023–2024 and 2024–2025 seasons. This relationship was most consistent in the 2022–2023 season, when the 80% quantile interval of state/jurisdiction-specific selected lags ranged from 1 to 5 weeks. This pattern reversed in the 2025–2026 season with the largest correlations generally occurring when influenza led RSV by a median of 4 weeks (80% quantile interval range: 0 to 9 weeks). The 2018–2019 and 2019–2020 seasons were broadly similar to the 2022–2023, 2023–2024, and 2024–2025 seasons (Figure S12 and Figure S13).

The selected lags involving COVID-19 were more variable across seasons and states/jurisdictions. The largest correlations generally occurred when COVID-19 lagged influenza in the 2022–2023 season, led influenza in the 2023–2024 and 2024–2025 seasons, and was closely synchronized with influenza in the 2025–2026 season. The relationship between COVID-19 and RSV was also heterogeneous, with the 80% quantile intervals spanning both lead and lag relationships in the 2023–2024, 2024– 2025, and 2025–2026 seasons.

The geographic distribution of selected lags suggested regional clustering (Figure 3). During the 2023–2024 and 2024–2025 seasons, Southeastern states/jurisdictions tended to show patterns in which COVID-19 lagged influenza and RSV, whereas Northwestern and Western states/jurisdictions more often showed patterns in which COVID-19 led influenza and RSV. In the 2025–2026 season, Northwestern and Western states/jurisdictions more often showed COVID-19 and influenza leading RSV. During the 2024–2025 and 2025–2026 seasons, many Western states did not have statistically significant correlations (shown in gray) involving COVID-19. The supplementary analyses using NREVSS test positivity data were broadly consistent with these patterns (Figure S3).

**Figure 3.**
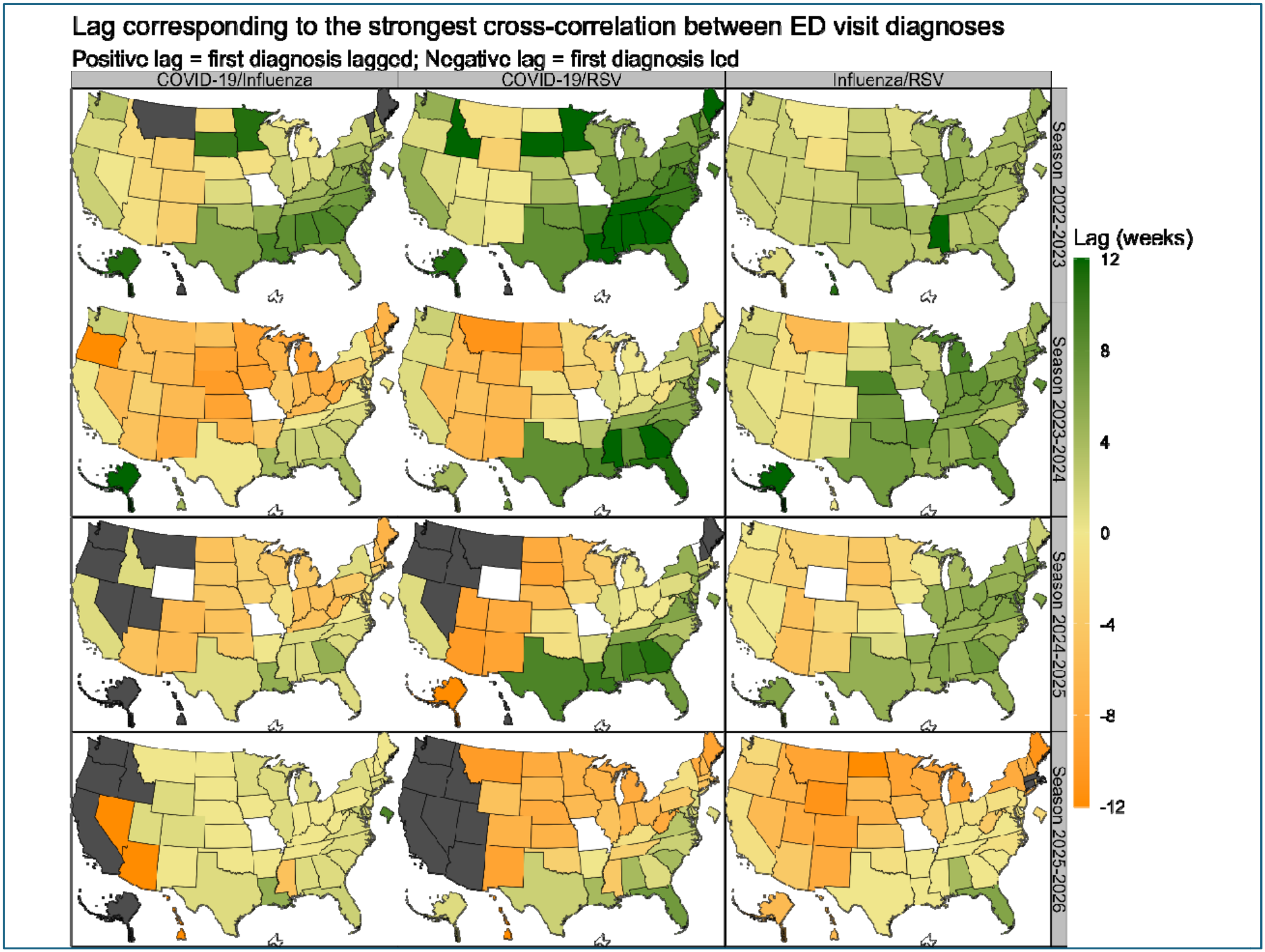
State-level geographic distribution of lag patterns, from the National Syndromic Surveillance Program (NSSP). The maps show the lag corresponding to the largest Pearson correlation coefficient for each disease pair, state/jurisdiction, and season. Green indicates positive lags, where the first disease lagged the second disease; orange indicates negative lags, where the first disease led the second disease. White indicates data unavailability. Gray indicates states/jurisdictions excluded when the 95% confidence interval (CI) included zero, indicating no statistically significant correlation (Figure S7).

### Decomposition of GLMMs showed dominant persistence of the same disease

The model decomposition of Bayesian hierarchical GLMMs showed that persistence of the same disease accounted for the largest share of improvement in predictive performance across all diseases and seasons, 59.8%–63.3% for influenza, 53.5%– 71.5% for RSV, and 64.7%–77.2% for COVID-19 (Figure 4). This indicates that ED visits associated with each disease in the previous week were the strongest predictors of ED visits associated with the same disease in the current week.

**Figure 4.**
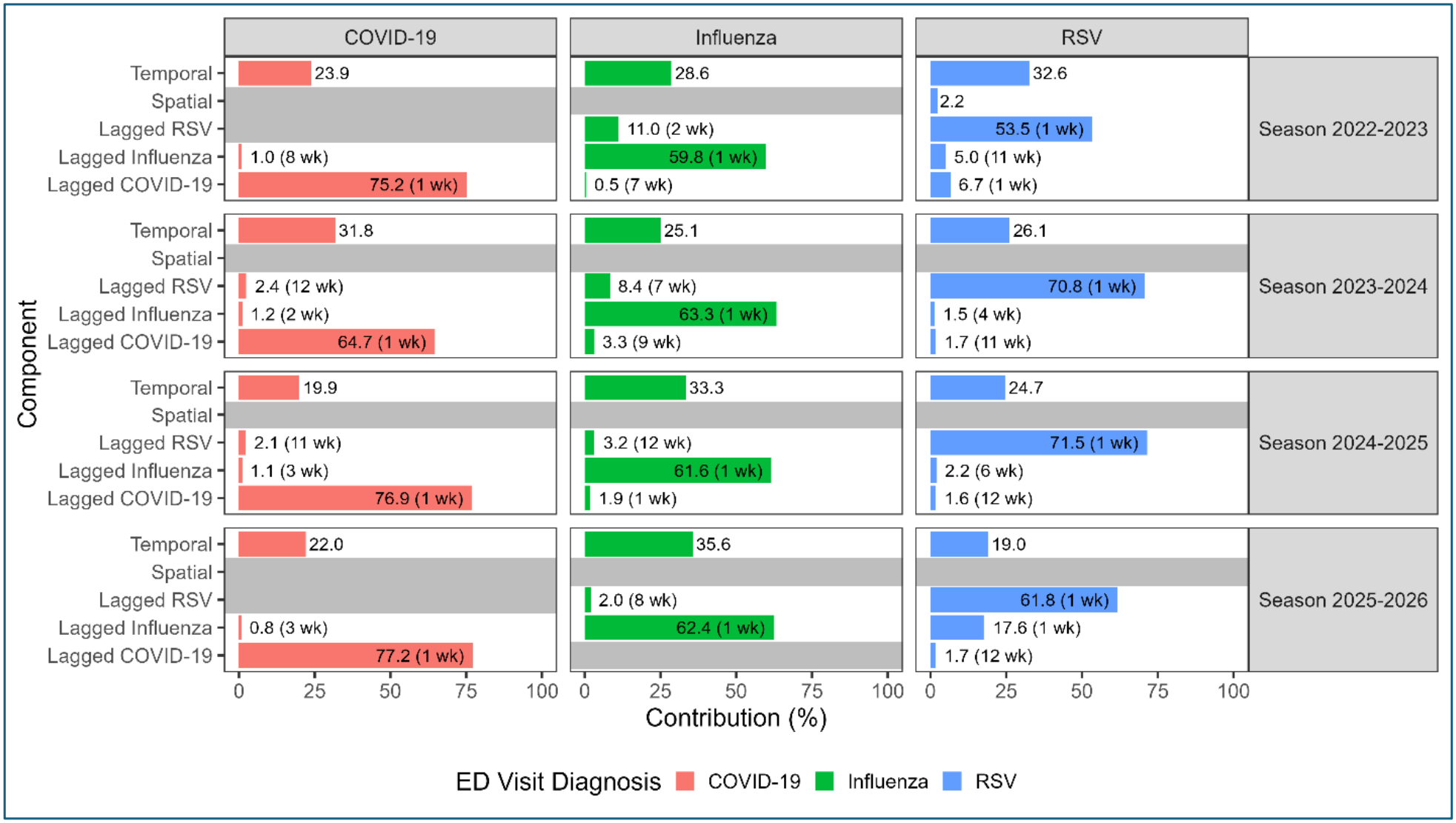
Model-based decomposition of WAIC improvement. Bars show Shapley-based relative contributions of model components to improvement in the Watanabe-Akaike information criterion (WAIC) for the best-fitting Bayesian hierarchical GLMM for each disease and season. Components include persistent geographic difference, shared temporal structure, same-disease persistence, and cross-disease dependence terms. Same-disease persistence was represented by a one-week lag and the selected cross-disease lags are represented in parentheses. Gray bars indicate components that were not selected in the best-fitting model. Contributions are expressed as percentages of total WAIC improvement, and larger percentages indicate greater contribution to model fit.

The shared temporal structure, representing seasonal patterns shared across states/jurisdictions, was the second most important contributor, accounting for 25.1%– 35.6% for influenza, 19.0%–32.6% for RSV, and 19.9%–31.8% for COVID-19. This suggests that common temporal processes provided substantial additional predictive information beyond recent same-disease activity.

The cross-disease dependence terms contributed little to model fit. Several terms were not selected in the best-fitting models, indicating that they did not improve predictive performance after accounting for recent activity of the same disease and shared seasonality. Most selected terms contributed less than 10% of WAIC improvement. The largest cross-disease contribution occurred in the RSV model during the 2025–2026 season, when lagged influenza activity contributed 17.6% of WAIC improvement. Other cross-disease contributions were smaller (ranging from 0.5–11.0%). Thus, activity of one disease did not consistently improve prediction of the activity of another disease.

The persistent geographic difference among states/jurisdictions contributed little to model fit and was not selected in most of the best-fitting models. This component was selected only in the RSV model in the 2022–2023 season, where it contributed 2.2% of WAIC improvement. Overall, this suggests that geographic differences in disease activity were not steady over time but instead varied dynamically.

## Discussion

We showed that periods with increased ED visits with a discharge diagnosis of COVID-19, influenza, or RSV substantially overlapped from 2022 to 2026, with heterogeneous timing across seasons and states/jurisdictions. At the national level, the selected cross-correlation lags indicated that ED visits associated with RSV generally occurred earlier than those associated with influenza and COVID-19 during the 2022–2023, 2023–2024, and 2024–2025 winter respiratory seasons, but occurred later in the 2025–2026 season. The relative timing between influenza and COVID-19 varied across the first three seasons, but were more closely synchronized during the 2025–2026 season. In comparison, the selected lags varied substantially across states/jurisdictions. These findings indicate that respiratory virus co-occurrence cannot be accurately summarized by a single national pattern. For surveillance and preparedness, this means that relative timing observed in one season may not generalize to the next, and national indicators may not capture jurisdictional differences in epidemic curves. Supplementary analyses using NREVSS test positivity data showed broadly similar timing patterns across surveillance systems.

The relative timing of RSV and influenza activity provides useful context for interpreting post-pandemic respiratory virus dynamics. Supplementary analyses showed that timing of RSV and influenza in the 2022–2023, 2023–2024, and 2024–2025 seasons was broadly similar to timing in the 2018–2019 and 2019–2020 seasons. This similarity suggests a partial re-emergence of historical seasonal structure following the substantial disruption of influenza and RSV circulation during the 2020–2021 and 2021– 2022 seasons. However, the 2025–2026 season differed from earlier seasons, with the largest correlations occurring when ED visits associated with RSV lagged ED visits associated with influenza and COVID-19. One plausible contributor is the use of RSV monoclonal antibody products for infants and some young children, and RSV vaccines for older adults and pregnant women [26] [27] [28] [29]. These products are intended to prevent severe RSV disease and may influence ED visit patterns, although this study was not designed to determine whether they changed the timing of RSV activity. While infants, pregnant women, and older adults were eligible for RSV prevention products beginning in 2023, RSV ED visits were later across all age groups in 2025–2026, including those not recommended for monoclonal antibody or vaccine use. This suggests that usage of these products may only offer a partial explanation of the trends observed.

The relative timing of COVID-19 and influenza also varied across seasons. The selected lags indicated that COVID-19 generally lagged influenza in the 2022–2023 season, led influenza in the 2023–2024 and 2024–2025 seasons, and was highly synchronized with influenza across most states/jurisdictions in the 2025–2026 season. In the 2025–2026 season, influenza dynamics may have been influenced by the emergence of influenza A(H3N2) subclade K, an antigenically drifted virus that became predominant among genetically characterized A(H3N2) viruses [30]. Nevertheless, the lack of consistent lead and lag patterns can help inform seasonally timed public health strategies like vaccination against influenza and COVID-19 [31] [32]. Because winter epidemic timing varied for influenza and COVID-19 across seasons and states/jurisdictions, projecting the relative timing of the two pathogens remains challenging.

The geographic heterogeneity in relative timing that we identified can help inform surveillance and situational awareness. National indicators are useful for broad season characterizations but do not capture important jurisdictional differences. The regional clustering of lead and lag patterns suggests that temporal differences in virus activity may be influenced by geographically structured drivers, such as climate, school calendars, travel patterns, population density, health care seeking, testing practices, or differences in population immunity [33] [34] [35]. These findings are consistent with earlier work showing spatial clustering in influenza timing [36].

Although temporal differences in virus activity varied across seasons and states/jurisdictions, the relative contribution to predictive performance of model components identified by our decomposition analysis was broadly consistent over time. Persistence of the same disease was the dominant contributor to model fit, indicating that ED visits associated with each disease in the current week were strongly predicted by ED visits associated with the same disease in the previous week. Shared temporal structure also explained a substantial fraction of model fit, consistent with common seasonality across states/jurisdictions. In contrast, cross-disease dependence terms contributed little, suggesting limited additional predictive information from other-disease activity at the population surveillance scale. Our findings can contribute to forecasting development and seasonal preparedness and are consistent with current respiratory virus forecasting approaches, which generate disease-specific forecasts for COVID-19, influenza, and RSV at both national and state levels [37] [38] [39]. However, the contributions varied across diseases and seasons, indicating that these predictive relationships are not static and should be evaluated routinely.

Recent transmission modeling studies have suggested possible interaction between influenza and RSV [5] [14] and among COVID-19, influenza, and RSV [15], including potential mechanistic evidence for competitive interactions. Our findings are not necessarily inconsistent with these studies, as our analysis addressed a different question. We quantified the predictive contribution of lagged ED visits associated with other diseases in state-level surveillance data rather than estimating mechanistic transmission interactions directly. Chen et al. [5] applied mechanistic transmission modeling to laboratory surveillance data, and Liu et al. [15] applied covariate-adjusted distributed-lag models and mechanistic modeling to pathogen positivity data. These differences limit direct comparison with our study. The comparatively small contribution and varied cross-disease lag terms identified here suggest that, at the population surveillance scale, persistence of the same disease and shared seasonality explain more variation than lagged ED visits associated with other diseases. This interpretation is consistent with recent work showing heterogeneous timing of COVID-19, influenza, and RSV in the United States [16] and with broader work emphasizing the difficulty of distinguishing shared drivers from direct interactions among viruses using surveillance data alone [13] [40] [41].

This study has several limitations. First, the primary analyses focused on winter respiratory seasons. This restriction improved comparability across COVID-19, influenza, and RSV but omitted important COVID-19 activity during summer periods. Full-year sensitivity analyses showed broadly similar overall conclusions, although correlations involving COVID-19 were generally lower when summer activity was included. Second, the ED visit data reflect health care utilization and diagnostic and syndromic coding rather than true infection incidence. ED visit percentages may be affected by care-seeking behavior, testing practices, reporting completeness, and changes in surveillance coverage across states/jurisdictions and over time [42]. The data did not include denominator counts (total number of ED visits), preventing explicit accounting for differences in precision associated with total ED visit volume. This limitation may affect estimated associations and uncertainty. Third, this analysis did not include external covariates. The shared temporal structure term captures common temporal forcing but does not identify the specific drivers. Future work could evaluate whether these patterns are associated with climate conditions, immunization and vaccination uptake, or differences in health care utilization. Fourth, state/jurisdiction random effects were modeled independently. Although these contributed little to model fit, dependence between neighboring states was not explicitly modeled. Fifth, age was not included, although respiratory virus burden, eligibility, and ED utilization vary substantially by age group. Finally, this ecological study could not directly measure individual-level viral interference, cross-immunity, susceptibility, or co-infection. Cross-disease regression terms should therefore be interpreted as population-level associations, not as direct indicators of biological interactions. Detecting individual-level interactions would require different data sources or study designs, such as linked laboratory-confirmed infection data, age-stratified analyses, co-infection studies, or mechanistic models informed by immunologic data.

## Conclusions

Periods of increased activity associated with COVID-19, influenza, and RSV overlapped from 2022 to 2026 in the United States, with heterogeneous timing across seasons and states/jurisdictions. ED visits associated with RSV generally occurred earlier than ED visits associated with influenza and COVID-19 during the 2022–2023, 2023–2024, and 2024–2025 seasons, but this pattern reversed in the 2025–2026 season. COVID-19 timing relative to influenza was more variable. Model decomposition suggested that co-occurrence patterns were explained primarily by persistence of the same disease and shared temporal structure, with comparatively limited contribution from cross-disease dependence. These findings support current respiratory virus forecasting approaches that generate disease-specific forecasts, while highlighting the importance of state-level monitoring to identify jurisdictional differences in co-occurrence timing.

## Supplementary Materials

### Correlation analysis using National Respiratory and Enteric Virus Surveillance System (NREVSS) laboratory test positivity data

Supplementary analyses used laboratory test positivity data from the National Respiratory and Enteric Virus Surveillance System (NREVSS). The NREVSS outcomes were weekly laboratory-confirmed test positivity for SARS-CoV-2, influenza, and RSV [19]. For influenza, test positivity was based on clinical laboratory results from NREVSS and influenza collaborating laboratories. Data were reported by Morbidity and Mortality Weekly Report (MMWR) week [43, 44] and aggregated to national (Figure S1) and 10 HHS regional levels. Both NSSP ED visit and NREVSS test positivity were used as proxy indicators of respiratory virus activity and compared to assess whether co-occurrence patterns were consistent across the two surveillance systems.

**Figure S1.**
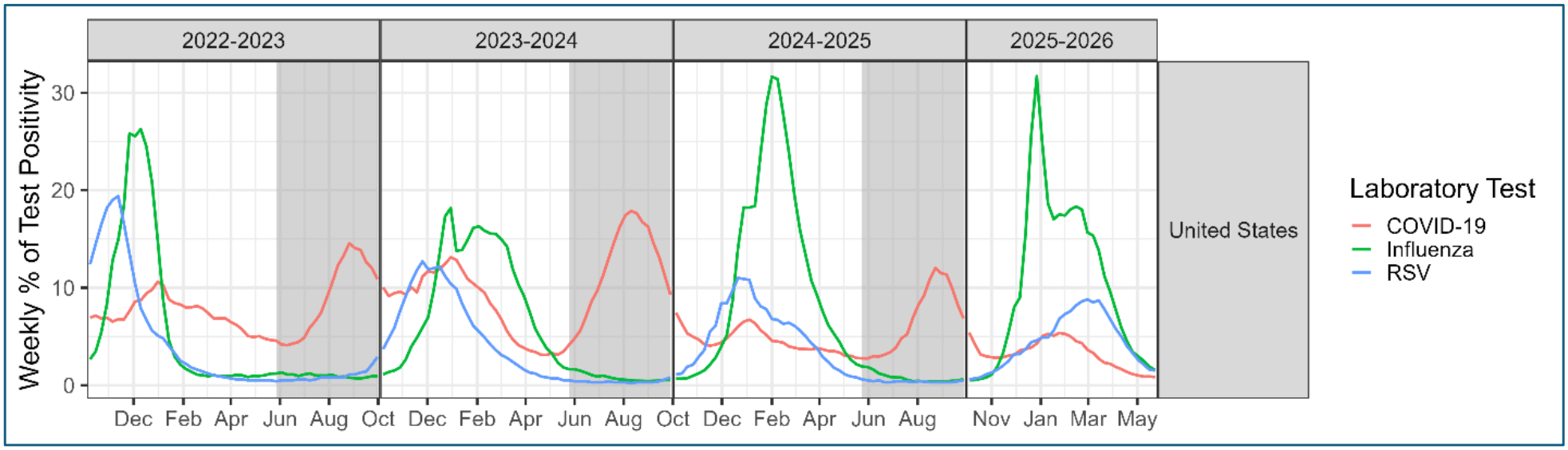
Weekly percentage of laboratory-confirmed test positivity for COVID-19, influenza, and RSV at the national level, from the National Respiratory and Enteric Virus Surveillance System (NREVSS). Winter respiratory seasons (white background) were defined as MMWR weeks 40–20, approximately October through May.

The cross-correlation analyses using NREVSS test positivity data showed broadly similar conclusions to analyses using NSSP ED visit data. At the national level, all disease pairs showed positive temporal associations across seasons, although the selected lags and relative timing patterns differed between surveillance systems (Figure S2). These differences likely reflect that NREVSS test positivity and NSSP ED visit percentages capture related but distinct measures of respiratory virus activity. Overall, the NREVSS analyses supported temporal heterogeneity in national co-occurrence patterns, with the timing and strength of associations varying by disease pair and season.

**Figure S2.**
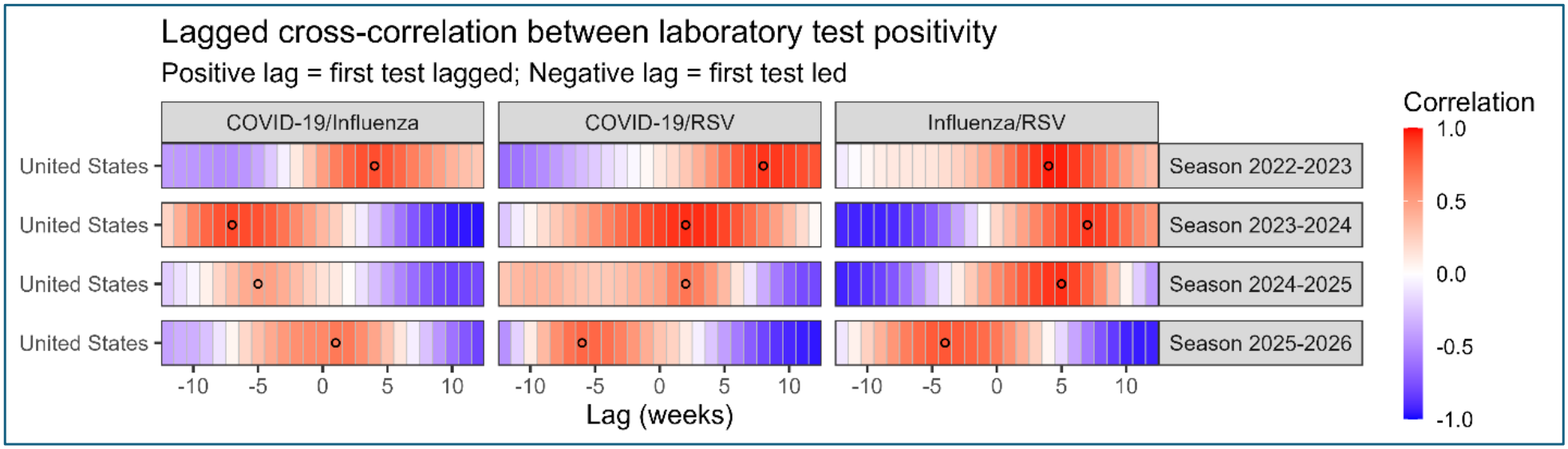
National lagged cross-correlations between weekly percentage of test positivity for each disease pair by season, from the National Respiratory and Enteric Virus Surveillance System (NREVSS). Positive lags indicate that the first disease lagged the second disease, whereas negative lags indicate that the first disease led the second disease. Open black circles indicate the lag with the largest Pearson correlation coefficient.

At the HHS regional level, NREVSS analyses also showed temporal and spatial heterogeneity in co-occurrence timing (Figure S3). The lag corresponding to the largest correlation varied, indicating that regional co-occurrence patterns were not uniform. Although exact lag estimates differed from those based on NSSP ED visit data, the NREVSS results were consistent with the main finding that post-pandemic co-occurrence patterns among COVID-19, influenza, and RSV varied across both time and geography.

**Figure S3.**
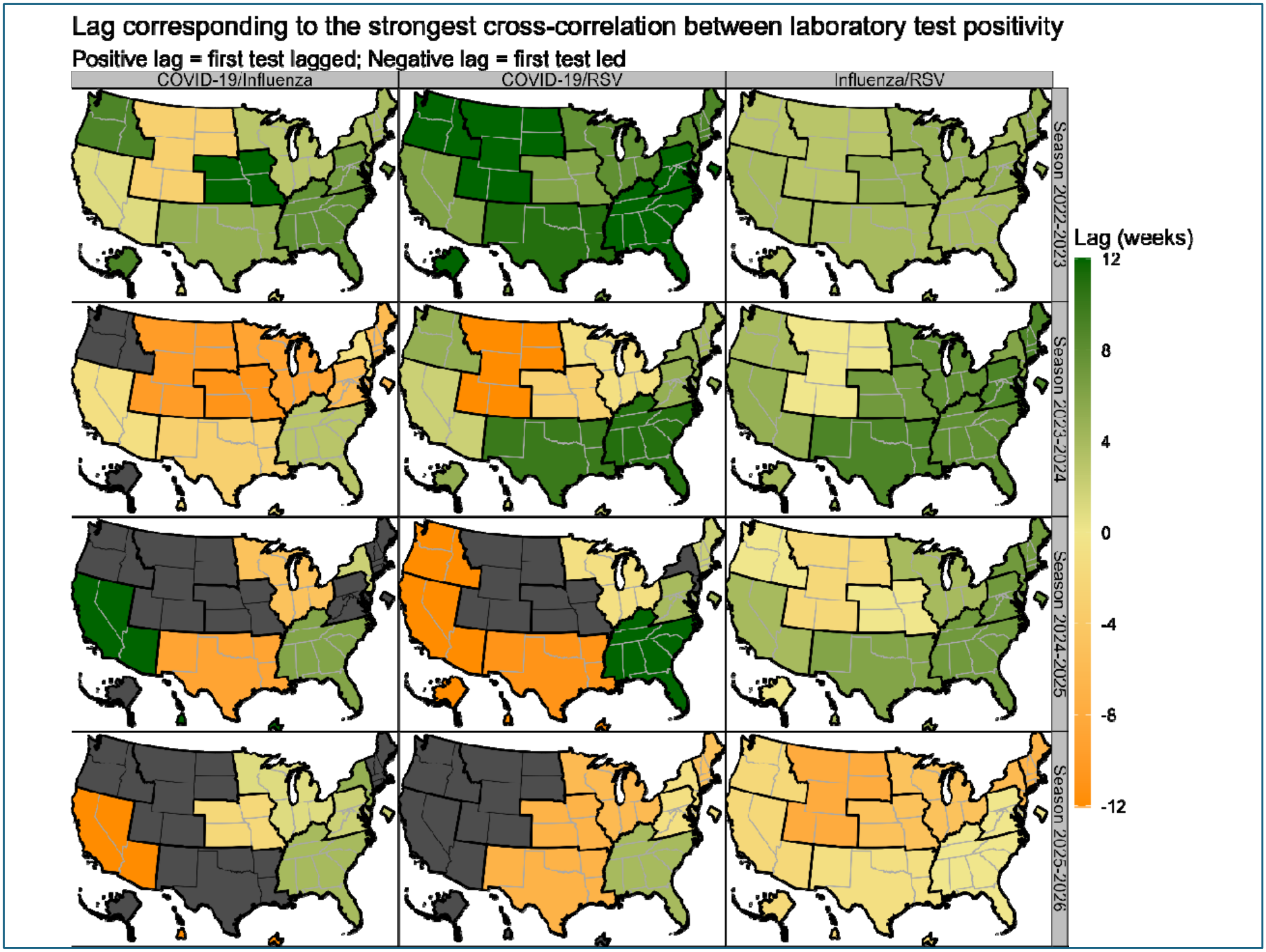
Regional-level geographic distribution of lag patterns, from the National Respiratory and Enteric Virus Surveillance System (NREVSS). The maps show the lag corresponding to the largest Pearson correlation coefficient for each disease pair, region, and season. Green indicates positive lags, where the first disease lagged the second disease; orange indicates negative lags, where the first disease led the second disease. Gray indicates regions excluded due to 95% confidence interval (CI) included zero. Geographic patterns show regional heterogeneity in co-occurrence timing.

### Correlation analysis using National Syndromic Surveillance Program (NSSP) emergency department (ED) visit data

#### Winter respiratory season, 2022–2026

The national lagged cross-correlation estimates were strongly positive for all disease pairs and seasons. The 95% block-bootstrap confidence intervals for the selected lags remained above zero (Figure S4), supporting positive temporal association and suggesting that the lag relationships were not solely driven by short-term fluctuations.

**Figure S4.**
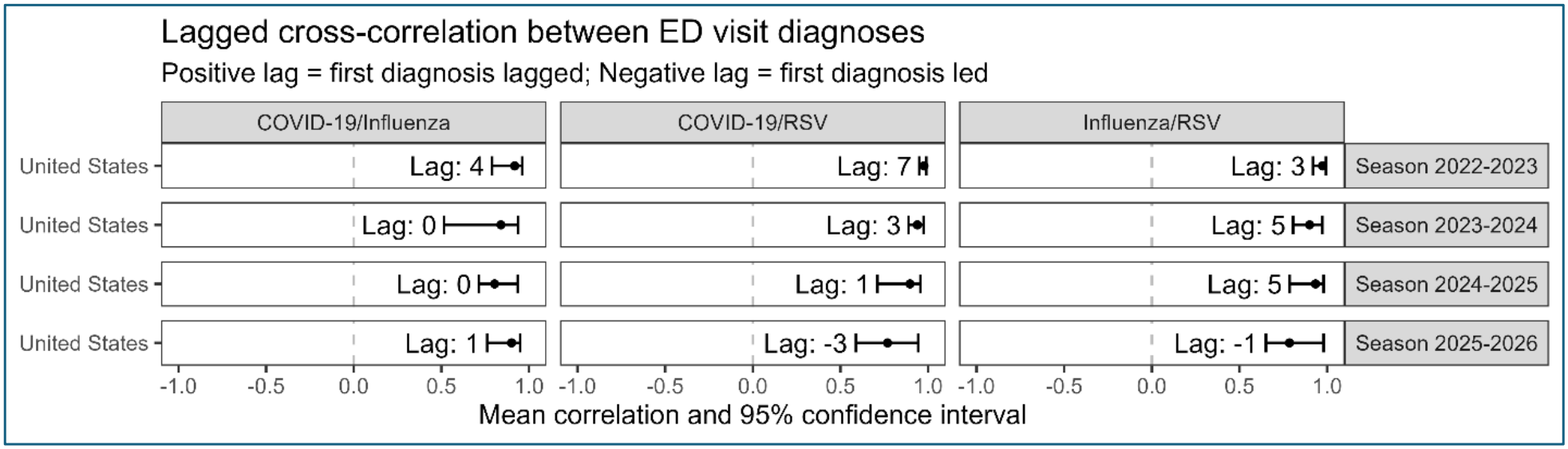
National lagged cross-correlations between weekly percentage of emergency department (ED) visits for each disease pair by season, from the National Syndromic Surveillance Program (NSSP). The selected lag was the lag with the largest Pearson correlation coefficient. Positive lags indicate that the first disease lagged the second disease, whereas negative lags indicate that the first disease led the second disease. Points indicate the mean Pearson correlation coefficient, and bars indicate 95% block-bootstrap confidence intervals.

The state-level lagged cross-correlation estimates (Figure S6) were broadly consistent with observed peak timing (Figure S8). The two approaches capture complementary features of co-occurrence timing. Peak timing differences summarize only the difference between the maximum activity weeks of two diseases within a season and therefore provide a single point estimate of relative timing. In contrast, lagged cross-correlation evaluates the similarity between the epidemic curves across a range of lags, allowing temporal alignment to be assessed across the broader winter activity period rather than only at the peak week. Thus, consistency between the two approaches supports the robustness of the observed lag patterns, while discrepancies reflect differences in epidemic curve shape.

**Figure S5.**
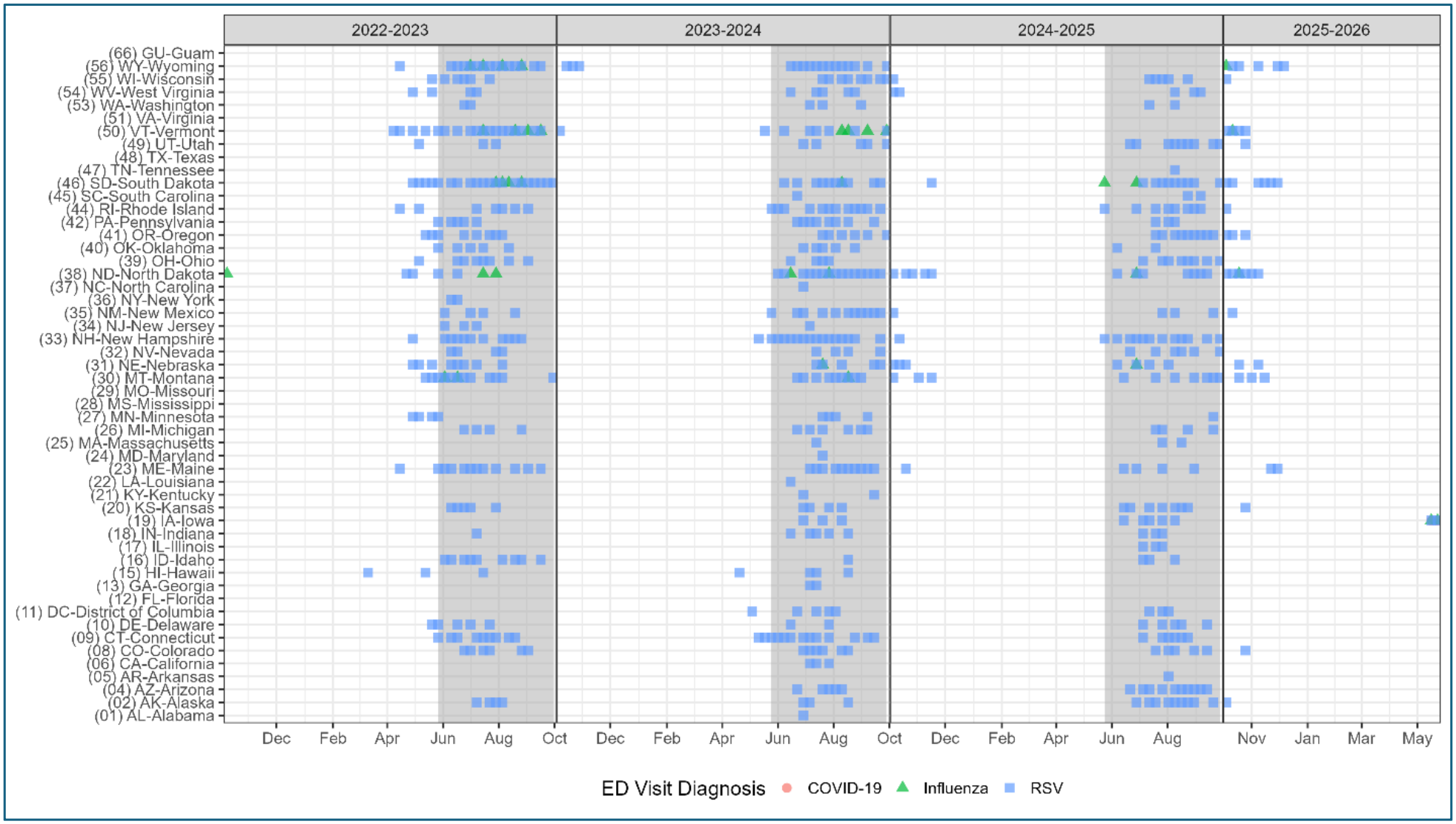
Zero values in the weekly percentage of emergency department (ED) visits associated with COVID-19, influenza, or RSV at the state level, from the National Syndromic Surveillance Program (NSSP). Symbols indicate observations with a reported value of zero. Winter respiratory seasons (white background) were defined as MMWR weeks 40–20, approximately October through May. Overall, 712 (2.53%) observations were zero: 2 (0.02%) for COVID-19, 35 (0.37%) for influenza, and 675 (7.18%) for RSV. During winter respiratory seasons, 109 (0.55%) observations were zero: 2 (0.03%) for COVID-19, 6 (0.09%) for influenza, and 101 (1.53%) for RSV.

**Figure S6.**
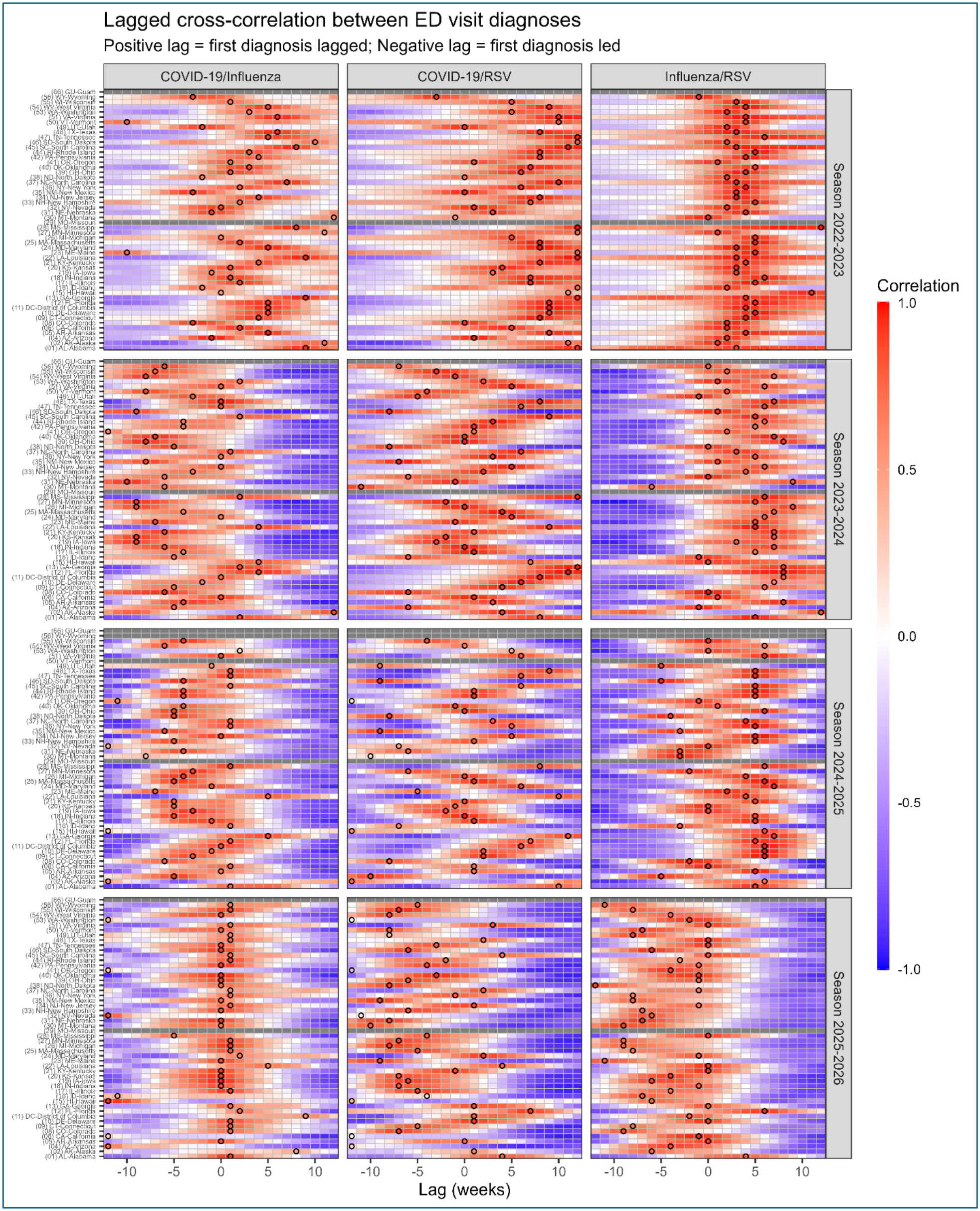
State-level lagged cross-correlations between weekly percentage of emergency department (ED) visits for each disease pair by season, from the National Syndromic Surveillance Program (NSSP). Positive lags indicate that the first disease lagged the second disease, whereas negative lags indicate that the first disease led the second disease. Open black circles indicate the lag with the largest Pearson correlation coefficient.

**Figure S7.**
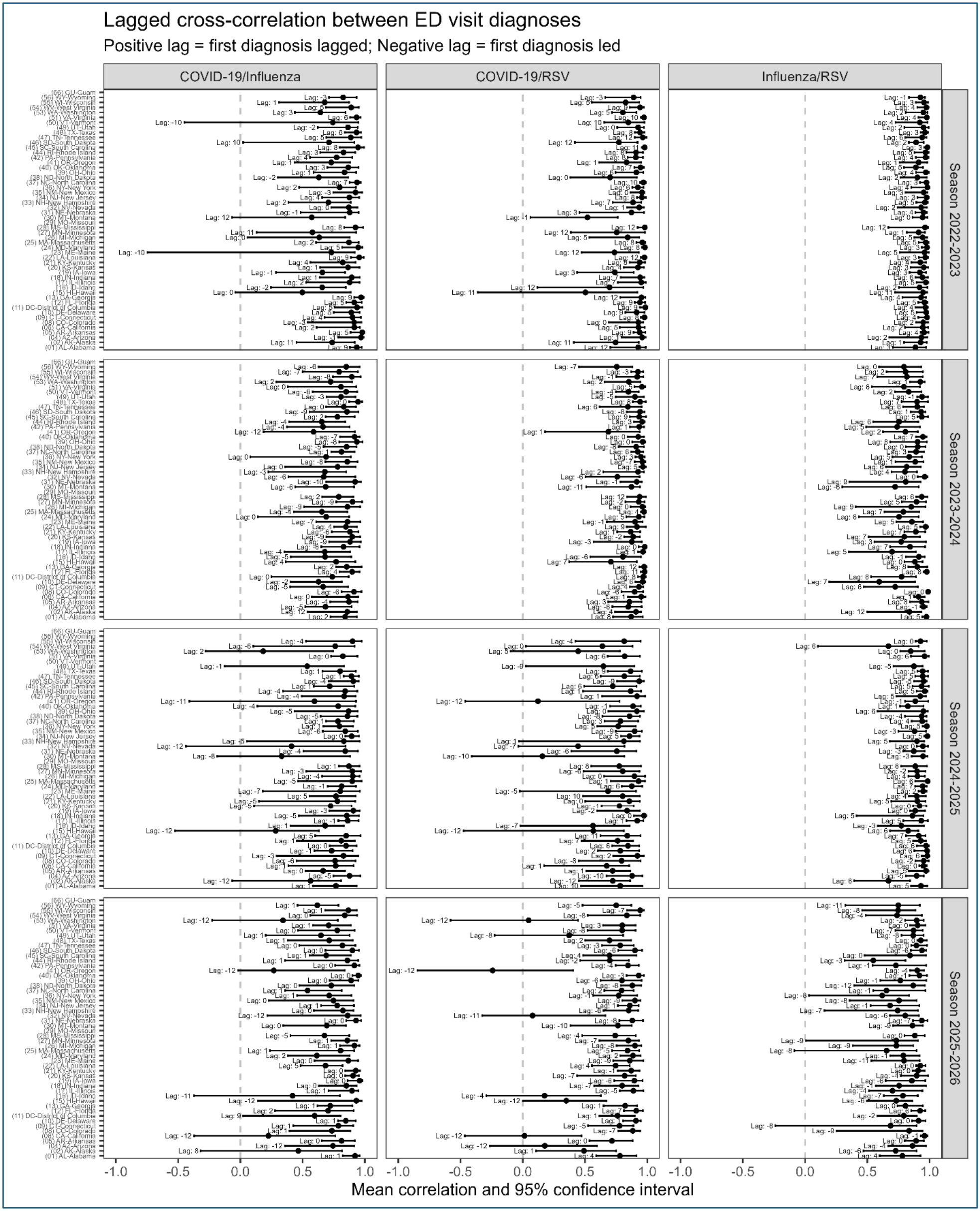
State-level lagged cross-correlations between weekly percentage of emergency department (ED) visits for each disease pair by season, from the National Syndromic Surveillance Program (NSSP). The selected lag was the lag with the largest Pearson correlation coefficient. Positive lags indicate that the first disease lagged the second disease, whereas negative lags indicate that the first disease led the second disease. Points indicate the mean Pearson correlation coefficient, and bars indicate 95% block-bootstrap confidence intervals.

**Table S1.** State-level lag distributions between weekly percentage of emergency department (ED) visits associated with COVID-19, influenza, and RSV during the 2022–2023, 2023–2024, 2024–2025, and 2025–2026 seasons, from the National Syndromic Surveillance Program (NSSP). The selected lag was the lag with the largest Pearson correlation coefficient. Positive lags indicate that the first disease lagged the second disease, whereas negative lags indicate that the first disease led the second disease. Values are median lag (in weeks), with the 80% quantile interval in parentheses.

| **Season** | **Difference, weeks** |  |  |
|  | COVID-19/Influenza | COVID-19/RSV | Influenza/RSV |
|---|---|---|---|
| **2022–2023** | +3 (-2, +9) | +8 (0, +12) | +3 (+1, +5) |
| **2023–2024** | -4 (-9, +2) | +1 (-7, +8) | +5 (0, +8) |
| **2024–2025** | -3 (-5, +1) | +1 (-9, +8) | +5 (-3, +6) |
| **2025–2026** | +1 (0, +1) | -5 (-8, +3) | -4 (-9, 0) |

**Figure S8.**
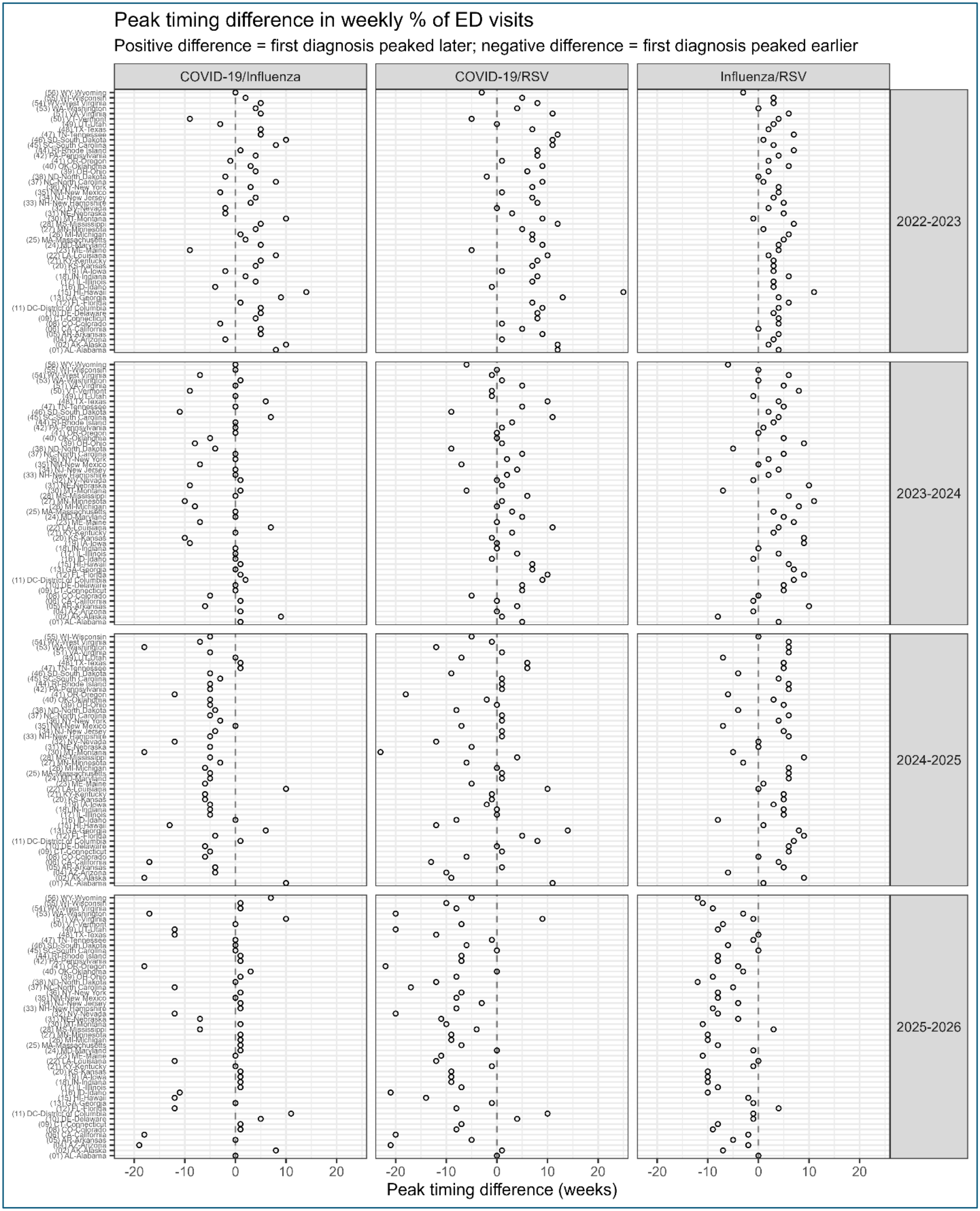
State-level peak timing difference between weekly percentage of emergency department (ED) visits for each disease pair by season, from the National Syndromic Surveillance Program (NSSP). Positive differences indicate that the first disease lagged, i.e., peaked later, whereas negative differences indicate that the first disease led, i.e., peaked earlier.

#### Full year, 2022–2025

The analyses using full-year data (MMWR weeks 40–39) showed broadly similar patterns to analyses restricted to the winter respiratory season, but correlations involving COVID-19 were generally lower (Figure S9, Figure S10 and Figure S11). The lower Pearson correlation coefficients reflect the inclusion of summer activity for COVID-19 that was not observed for influenza or RSV.

**Figure S9.**
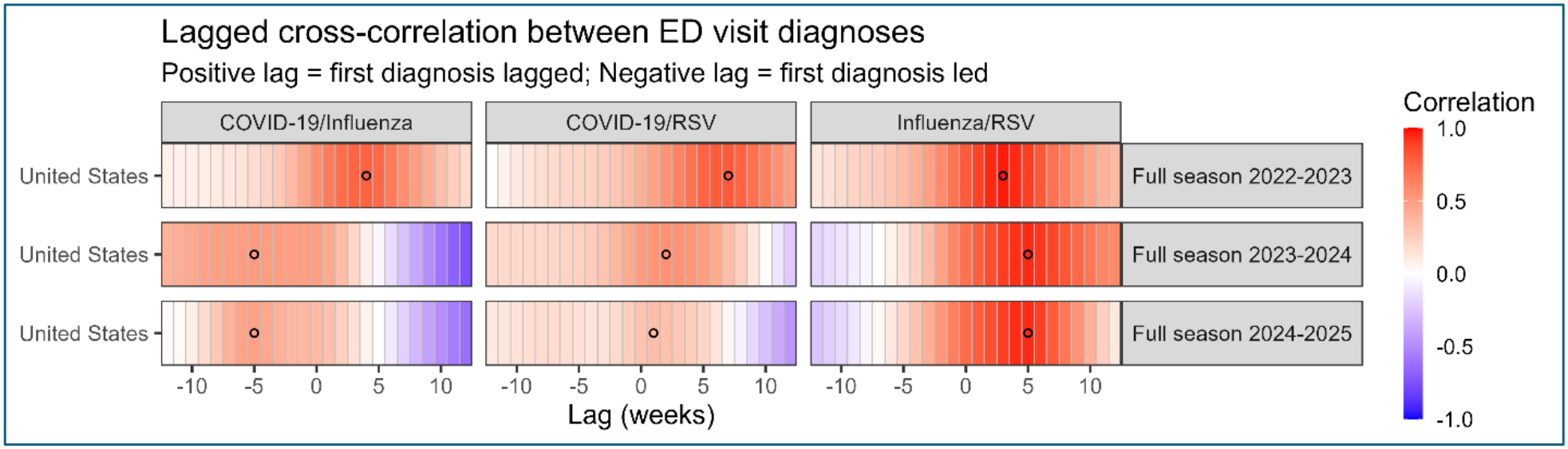
National lagged cross-correlations between weekly percentage of emergency department (ED) visits for each disease pair by year, from the National Syndromic Surveillance Program (NSSP). Positive lags indicate that the first disease lagged the second disease, whereas negative lags indicate that the first disease led the second disease. Open black circles indicate the lag with the largest Pearson correlation coefficient.

**Figure S10.**
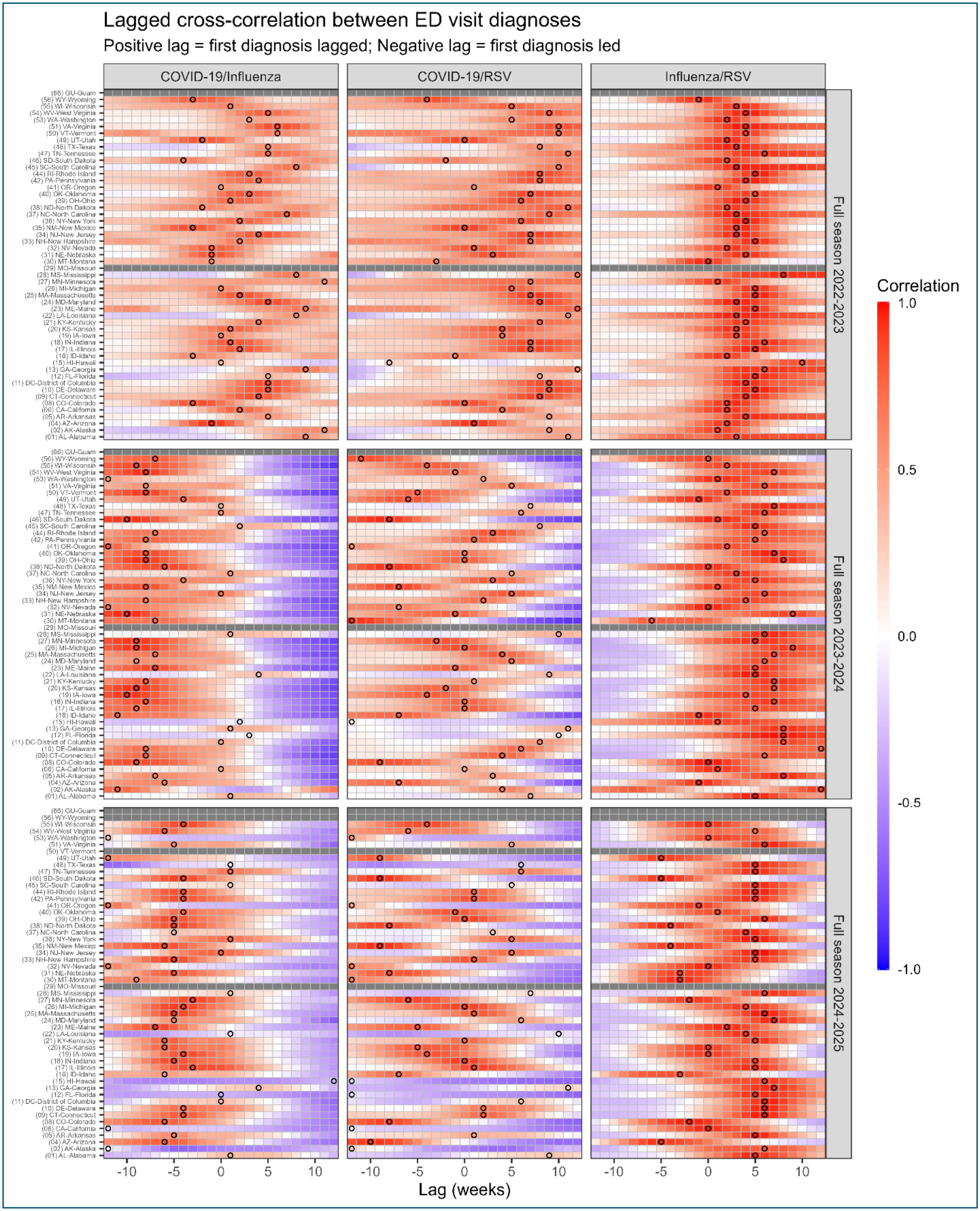
State-level lagged cross-correlations between weekly percentage of emergency department (ED) visits for each disease pair by year, from the National Syndromic Surveillance Program (NSSP). Positive lags indicate that the first disease lagged the second disease, whereas negative lags indicate that the first disease led the second disease. Open black circles indicate the lag with the largest Pearson correlation coefficient.

**Figure S11.**
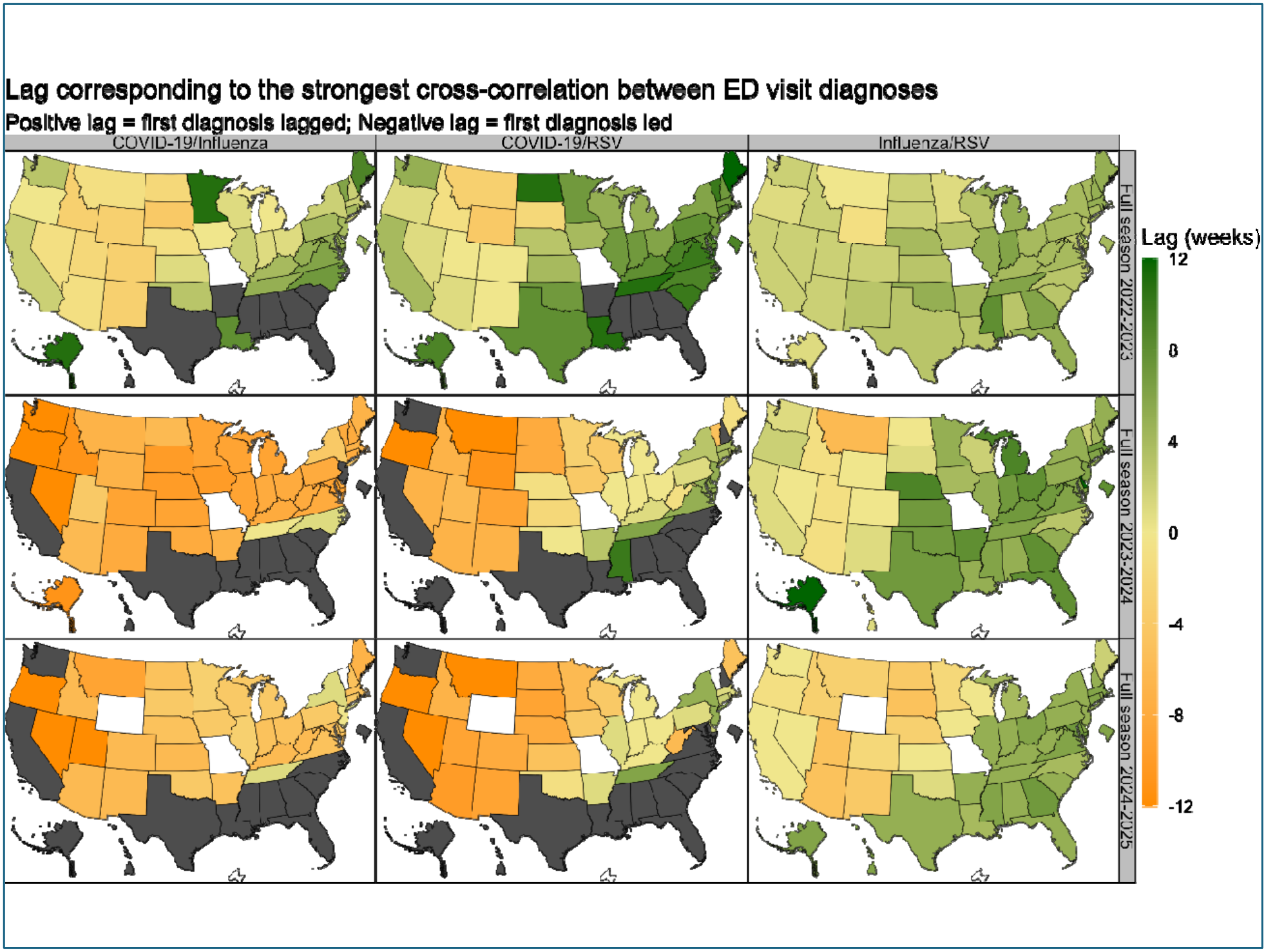
State-level geographic distribution of lag patterns. The maps show the lag corresponding to the largest Pearson correlation coefficient for each disease pair, state/jurisdiction, and year, from the National Syndromic Surveillance Program (NSSP). Green indicates positive lags, where the first disease lagged the second disease; orange indicates negative lags, where the first disease led the second disease. White indicates data unavailability. Gray indicates states/jurisdictions excluded due to 95% confidence interval (CI) included zero. Geographic patterns show regional heterogeneity in co-occurrence timing.

### Timing between influenza and RSV before COVID-19 pandemic, 2018–2020

To provide historical context for post-COVID-19 pandemic co-occurrence patterns, we conducted supplementary analyses comparing the relative timing of ED visits associated with influenza and RSV before and after the COVID-19 pandemic. The pre-COVID-19 period included the 2018–2019 and 2019–2020 seasons. The 2020–2021 and 2021–2022 seasons were excluded because respiratory virus circulation was substantially disrupted. The post-COVID-19 period included the 2022–2023, 2023–2024, and 2024–2025 seasons. The 2025–2026 season was not included in this comparison because the implementation of RSV immunization and vaccination may have affected RSV circulation and timing.

The pre-COVID-19 and post-COVID-19 periods showed broadly similar patterns in the relative timing between influenza and RSV, with two general clusters. In Eastern states/jurisdictions, RSV tended to lead influenza, and in Western states/jurisdictions, influenza and RSV were more closely aligned (Figure S12). Although some shifts were observed, the overall spatial structure of relative timing appeared broadly preserved after the COVID-19 pandemic disruption (Figure S13).

**Figure S12.**
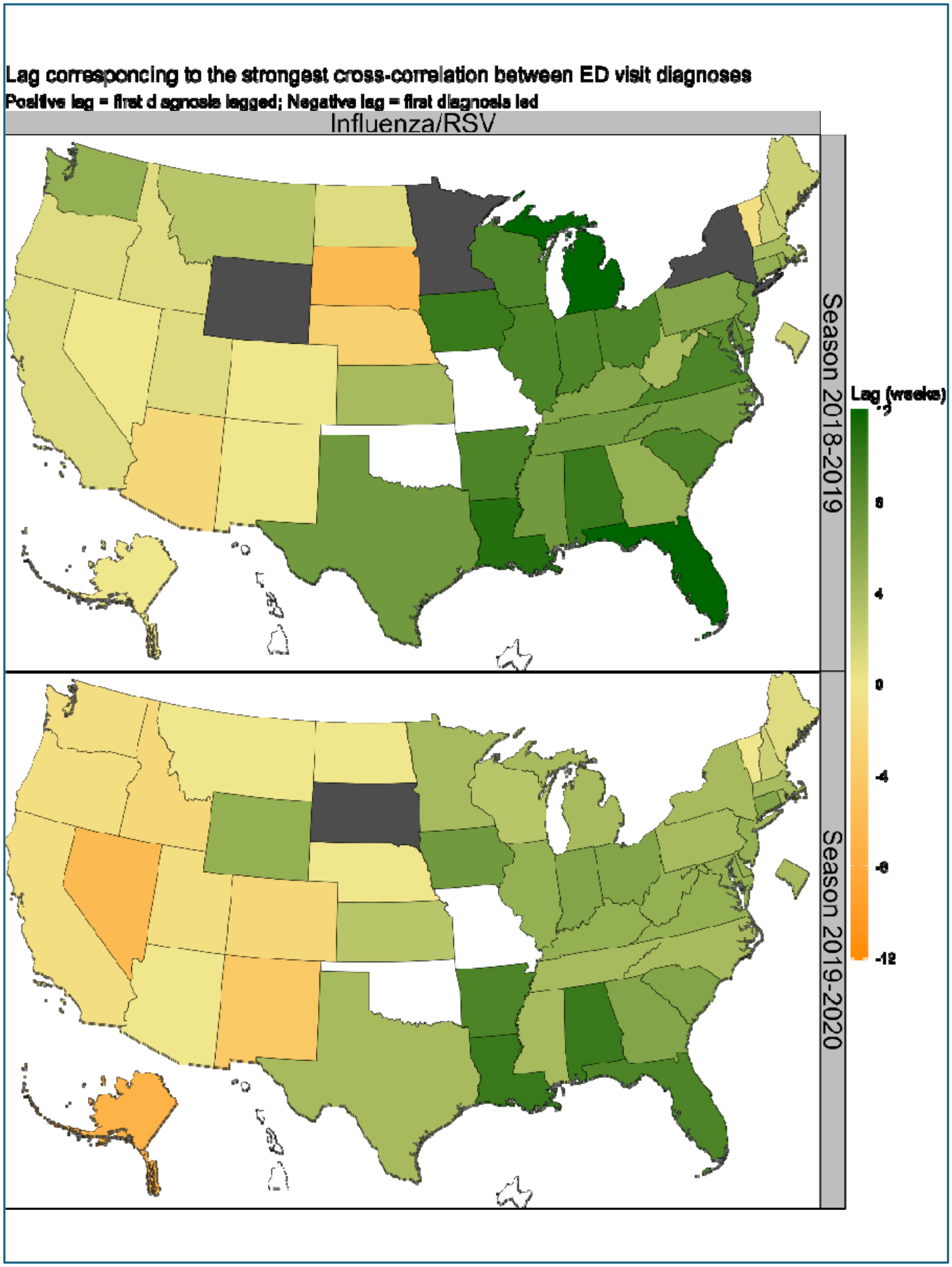
State-level geographic distribution of lag patterns, before COVID-19 pandemic, from the National Syndromic Surveillance Program (NSSP). The maps show the lag corresponding to the largest Pearson correlation coefficient for each state/jurisdiction and season. Green indicates positive lags, where influenza lagged RSV; orange indicates negative lags, where influenza led RSV. White indicates data unavailability. Gray indicates states/jurisdictions excluded due to 95% confidence interval (CI) included zero. Geographic patterns show regional heterogeneity in co-occurrence timing.

**Figure S13.**
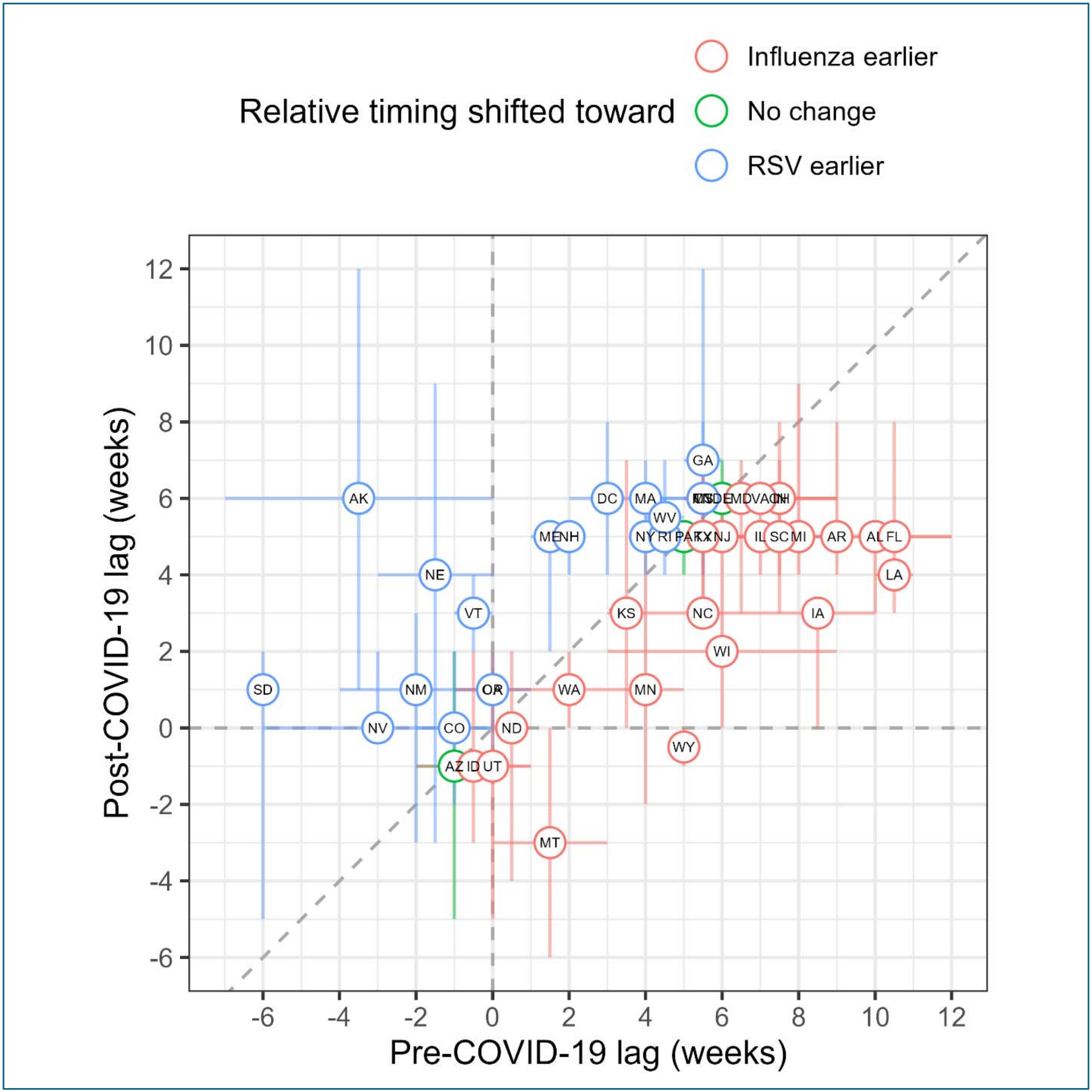
Comparison of lag patterns between pre-COVID-19 and post-COVID-19 periods. The x-axis shows the selected lag across pre-COVID-19 (2018–2019 and 2019–2020 seasons), and the y-axis shows the selected lag across post-COVID-19 (2022–2023, 2023–2024 and 2024–2025 seasons). Positive lags indicate that influenza lagged RSV, whereas negative lags indicate that influenza led RSV. Points above the diagonal (in blue color) indicate a shift toward RSV occurring earlier relative to influenza after COVID-19, whereas points below the diagonal (in red color) indicate a shift toward influenza occurring earlier. Each circle represents a state/jurisdiction. Points and bars show the median and range (minimum and maximum) of selected lags across seasons within each period.

### Decomposition of generalized linear mixed models (GLMMs)

#### GLMMs

Separate models were fitted for each disease (COVID-19, influenza, and RSV). The generic form was specified as

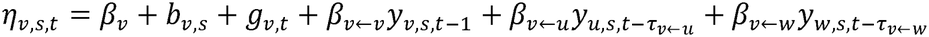

can be written explicitly as

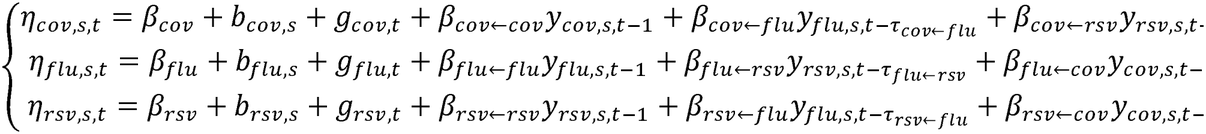

In these equations, the intercept *β*_*v*_ represents the average for disease *v*. The state-specific random effect *b*_*v,s*_ accounts for steady spatial heterogeneity in average across states/jurisdictions, and was assumed to be independent and normally distributed, i.e., 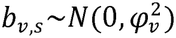.

The shared temporal random effect *g*_*v,t*_ provides a smooth representation of shared temporal structure, including seasonality, population behavior, health care seeking, reporting patterns, and other external drivers common to states/jurisdictions varying over time, and was modeled as a second-order random walk (RW2), i.e., 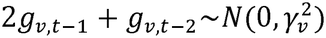.

The same-disease lagged term *β*_*v*←*v*_*y*_*v,s,t*−1_ represented first-order autoregressive (AR1) self-persistence dynamics. A positive coefficient *β*_*v*←*v*_ indicates that higher activity of disease *v* in the previous week *t* − 1 is associated with higher activity of the same disease in the current week *t*.

The cross-disease lagged terms (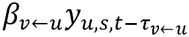 and 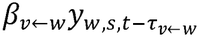) represented associated interactions between diseases, indicating the activity of disease *u* in the earlier week *t* − *τ*_*v*←*u*_ (and the activity of disease *w* in the earlier week *t* − *τ*_*v*←*w*_) associated with the activity of the outcome disease *v* in the current week *t*.

#### Model selection

Model fit was compared using the widely applicable information criterion (WAIC), sometimes also referred to as the Watanabe-Akaike information criterion. WAIC estimates expected out-of-sample predictive performance while accounting for effective model complexity. For each model *M*, WAIC was calculated as

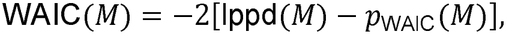

where lppd(*M*) is the log pointwise predictive density and *p*_WAIC_(*M*) is the effective number of parameters. Lower WAIC values indicate better predictive performance.

WAIC was used for model selection. First, we fitted models across all combinations of the five model components with alternative cross-disease lags from 1 to 12 weeks. Second, we identified the set of models *M* whose WAIC(*M*) were within 2 units of the lowest WAIC across all models. Among these similar predictive performance models, we selected the model with the lowest effective number of parameters *p*_WAIC_(*M*). This selected model determined the essential components and the lag values used in the subsequent decomposition.

#### Shapley-based decomposition

We calculated relative contributions by considering all possible orders in which components were included in the selected model. Let *C* denote the set of model components. For any subset of components *S* ⊆ *C*, let WAIC(*S*) denote the WAIC of the model including only the components in *S*. The improvement in model fit for subset *S* was defined as

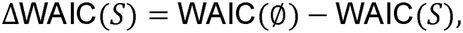

where WAIC(∅) is the WAIC of the baseline model, which included only the intercept term *β*_*v*_.

The average WAIC improvement contributed by component *c* was calculated as

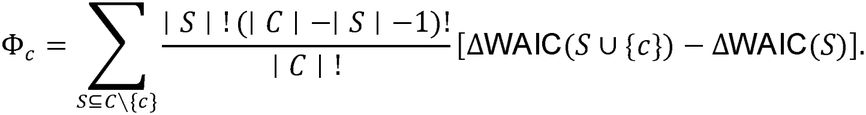

The relative contributions were then expressed as the share of total WAIC improvement:

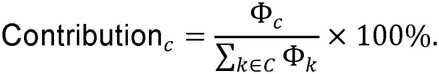

#### Winter respiratory season, 2022–2026

In model selection, the selected cross-disease lags varied across outcome diseases and seasons with similar predictive performance (Table S2). Several lag values were selected, indicating that these alternative lags had similar predictive performance and were not clearly distinguishable based on WAIC alone. Therefore, the lag was selected using the lowest effective number of parameters. The effective number of parameters (as a penalty term) is a continuous estimate of model complexity rather than a count of model terms. We used it as a complexity penalty when comparing models with similar WAIC values. Overall, these lags indicate that the structure was heterogeneous over time.

**Table S2.**
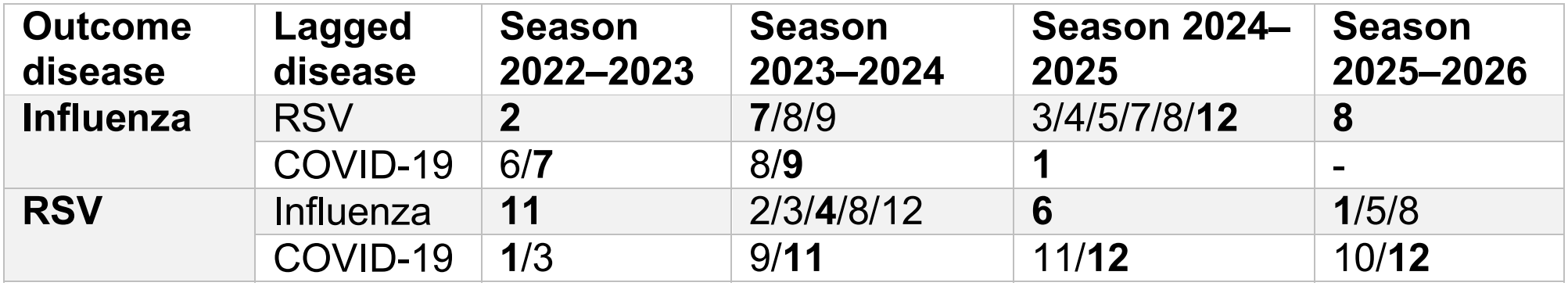
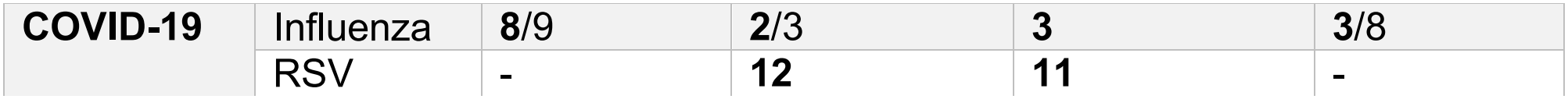
Cross-disease lags selected based on WAIC. Values indicate lagged weeks for cross-disease lagged terms among models with similar predictive performance, defined as WAIC values within 2 units of the lowest WAIC. Bolded values indicate the lag selected for component decomposition, chosen as the lag with the lowest effective number of parameters. Dashes indicate that the corresponding cross-disease lagged term was not preferred during model selection.

Posterior marginal distributions of lagged disease coefficients were consistent with the model decomposition results (Figure S14). Same-disease lagged coefficients were large, positive, and clearly separated from zero across diseases and seasons, indicating strong first-order self-persistence. These coefficients were generally highest for COVID-19, followed by influenza, and remained substantial for RSV. In contrast, selected cross-disease lagged coefficients were smaller, more variable across seasons, and often centered closer to zero. Some cross-disease coefficients showed positive associations, whereas others were weak or uncertain. Overall, these posterior distributions support the main decomposition finding that persistence of the same disease was the dominant feature of the observed ED visit dynamics, while cross-disease dependence provided comparatively limited additional explanatory value.

**Figure S14.**
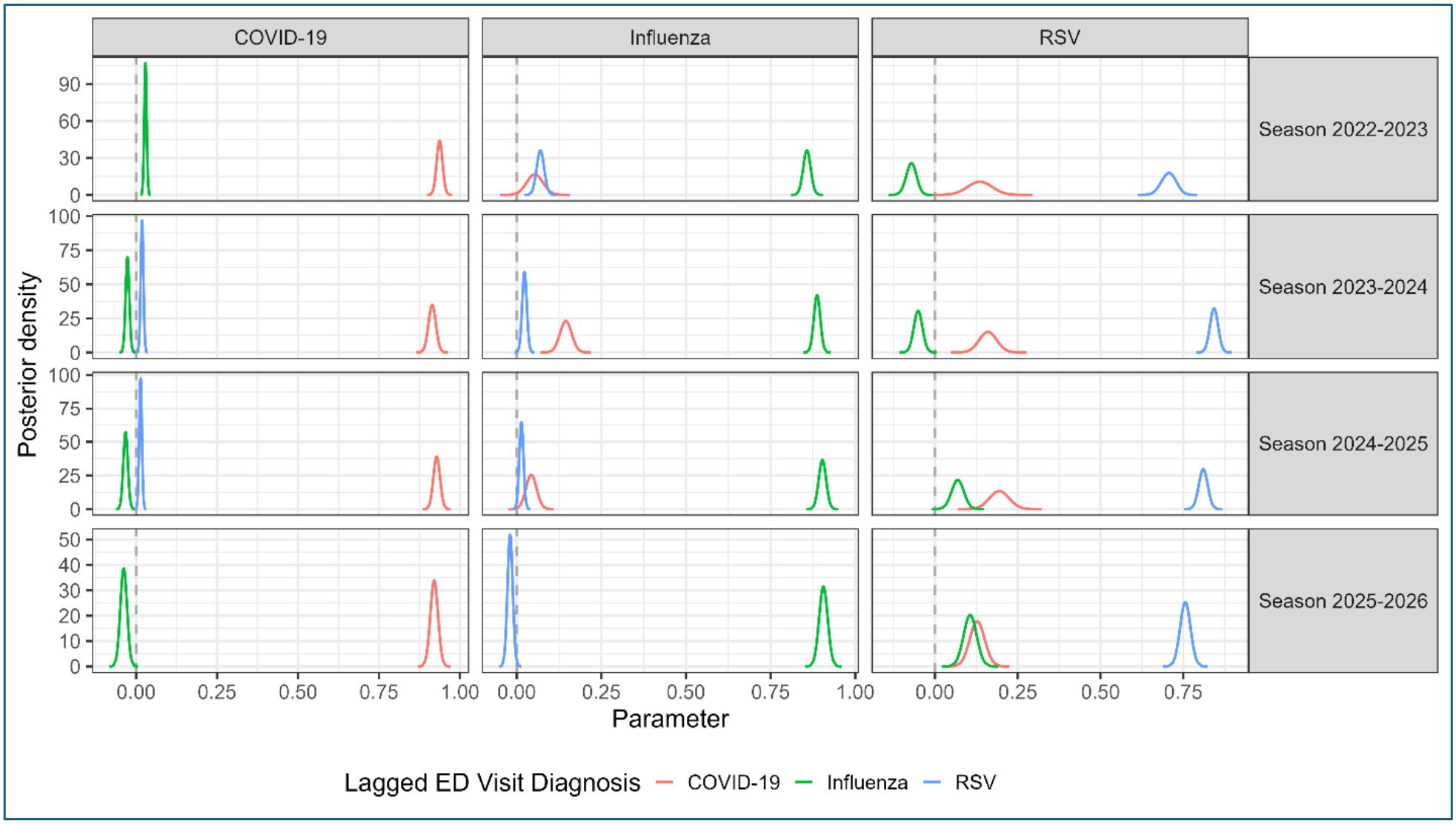
Posterior marginal distributions of lagged disease coefficients. Each curve shows a distribution of lagged disease coefficient from Bayesian hierarchical GLMM fitted using INLA. The dashed vertical line indicates zero. Curves centered near zero indicate weaker posterior evidence of association.

#### Full year, 2022–2025

Model-based decomposition using full-year data (MMWR weeks 40–39) showed patterns broadly consistent with analyses restricted to the winter respiratory season (MMWR weeks 40–20) (Figure S15). Persistence of the same disease remained the dominant contributor to model fit across diseases and seasons, indicating that the recent activity of each disease explained most of the predictable variation. Shared temporal structure also contributed substantially, while persistent geographic difference was not selected in several models. Cross-disease lagged terms contributed relatively little to WAIC improvement when selected, supporting limited evidence for strong cross-disease dependence.

**Figure S15.**
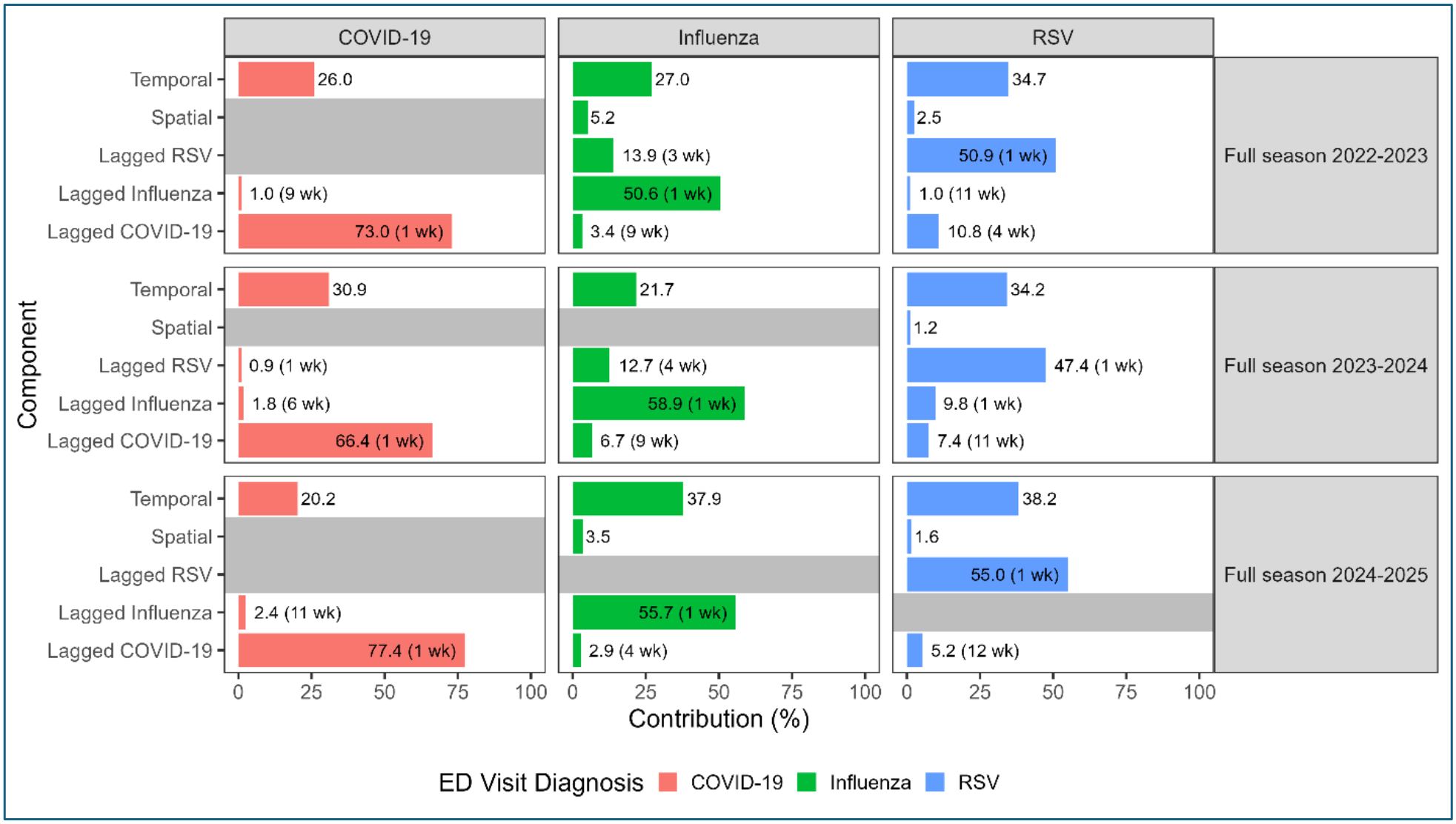
Model-based decomposition of WAIC improvement. The bars show Shapley-based relative contributions of model components to improvement in the Watanabe-Akaike information criterion (WAIC) for Bayesian hierarchical GLMMs. Components include persistent geographic difference, shared temporal structure, same-disease persistence, and cross-disease dependence terms. Same-disease persistence was represented by one-week lag and cross-disease lags were represented in parentheses. Contributions are expressed as percentages of total WAIC improvement. Larger percentages indicate greater contribution to model fit. Gray bars indicate components that were not selected in the model.

## Data Availability

The NSSP ED visit data analyzed during the current study are publicly available through https://data.cdc.gov/Public-Health-Surveillance/NSSP-Emergency-Department-Visit-Trajectories-by-St/rdmq-nq56/about_data.
The NREVSS test positivity data analyzed during the current study are publicly available through https://data.cdc.gov/Public-Health-Surveillance/Percent-of-Tests-Positive-for-Viral-Respiratory-Pa/seuz-s2cv/about_data, https://data.cdc.gov/Laboratory-Surveillance/Percent-Positivity-of-COVID-19-Nucleic-Acid-Amplif/gvsb-yw6g/about_data, https://data.cdc.gov/Laboratory-Surveillance/Percent-Positivity-of-Respiratory-Syncytial-Virus-/3cxc-4k8q/about_data, and https://gis.cdc.gov/grasp/fluview/fluportaldashboard.html.
All analyses were performed using R version 4.5.2. The R scripts supporting the findings of this study are accessible on GitHub at https://github.com/CDCgov/respiratory_virus-cooccurrence-us.

## Declarations

## Ethics approval and consent to participate

This activity was reviewed by CDC, deemed not research, and was conducted consistent with applicable federal law and CDC policy. See e.g., 45 C.F.R. part 46.102(l)(2), 21 C.F.R. part 56; 42 U.S.C. §241(d); 5 U.S.C. §552a; 44 U.S.C. §3501 et seq.

## Consent for publication

Not applicable.

## Availability of data and materials

- The NSSP ED visit data analyzed during the current study are publicly available through https://data.cdc.gov/Public-Health-Surveillance/NSSP-Emergency-Department-Visit-Trajectories-by-St/rdmq-nq56/about_data.
- The NREVSS test positivity data analyzed during the current study are publicly available through https://data.cdc.gov/Public-Health-Surveillance/Percent-of-Tests-Positive-for-Viral-Respiratory-Pa/seuz-s2cv/about_data, https://data.cdc.gov/Laboratory-Surveillance/Percent-Positivity-of-COVID-19-Nucleic-Acid-Amplif/gvsb-yw6g/about_data, https://data.cdc.gov/Laboratory-Surveillance/Percent-Positivity-of-Respiratory-Syncytial-Virus-/3cxc-4k8q/about_data, and https://gis.cdc.gov/grasp/fluview/fluportaldashboard.html.
- All analyses were performed using R version 4.5.2. The R scripts supporting the findings of this study are accessible on GitHub at https://github.com/CDCgov/respiratory_virus-cooccurrence-us.

## Competing interests

The authors declare that they have no competing interests.

## Funding

Not applicable.

## Authors’ contributions

Statements of contributions:

| **Contributor role** | **LYHC** | **SM** | **AC** | **XZ** | **GD** | **DK** | **PPS** | **BJS** | **MS** | **LAG** | **CR** | **AB** | **KR** | **DH** | **MB** | **RB** |
|---|---|---|---|---|---|---|---|---|---|---|---|---|---|---|---|---|
| **Conceptualization** | Yes | Yes | Yes | - | - | - | - | - | - | - | - | - | - | - | - | Yes |
| **Data curation** | - | - | - | - | - | - | - | - | Yes | - | - | Yes | Yes | Yes | - | - |
| **Formal analysis** | Yes | - | - | - | - | - | - | - | - | - | - | - | - | - | - | Yes |
| **Funding acquisition** | - | - | - | - | - | - | - | - | - | - | - | - | - | - | - | - |
| **Investigation** | Yes | Yes | Yes | - | - | - | - | - | - | - | - | - | - | - | - | Yes |
| **Methodology** | Yes | Yes | Yes | Yes | - | - | - | - | - | - | - | - | - | - | - | Yes |
| **Project administration** | Yes | - | - | - | - | - | - | - | - | - | - | - | - | - | - | Yes |
| **Resources** | - | - | - | - | - | - | - | - | - | - | - | - | - | - | - | - |
| **Software** | Yes | - | - | - | - | - | - | - | - | - | - | - | - | - | - | - |
| **Supervision** | - | Yes | - | - | - | - | - | - | - | - | - | - | - | - | Yes | Yes |
| **Validation** | Yes | Yes | Yes | Yes | Yes | Yes | Yes | Yes | - | Yes | Yes | - | - | - | Yes | Yes |
| **Visualization** | Yes | - | - | - | - | - | - | - | - | - | - | - | - | - | - | - |
| **Writing - original draft** | Yes | - | - | - | - | - | - | - | - | - | - | - | - | - | - | - |
| **Writing - review & editing.** | Yes | Yes | Yes | Yes | Yes | Yes | Yes | Yes | Yes | Yes | Yes | Yes | Yes | Yes | Yes | Yes |

- L. Y. H. Chan contributed to conceptualization, formal analysis, investigation, methodology, project administration, software, validation, visualization, drafting the original manuscript, and reviewing and editing the manuscript.
- S. Morris contributed to conceptualization, investigation, methodology, supervision, validation, and reviewing and editing the manuscript.
- A. Couture contributed to conceptualization, investigation, methodology, validation, and reviewing and editing the manuscript.
- X. Zhao contributed to methodology, validation, and reviewing and editing the manuscript.
- G. Derado contributed to validation and reviewing and editing the manuscript.
- D. Khan contributed to validation and reviewing and editing the manuscript.
- P. P. Salvatore contributed to validation and reviewing and editing the manuscript.
- B. J. Silk contributed to validation and reviewing and editing the manuscript.
- M. Sheppard contributed to data curation and reviewing and editing the manuscript.
- L. A. Grohskopf contributed to validation and reviewing and editing the manuscript.
- C. Reed contributed to validation and reviewing and editing the manuscript.
- A. Budd contributed to data curation and reviewing and editing the manuscript.
- K. Reinhart contributed to data curation and reviewing and editing the manuscript.
- D. Hawkins contributed to data curation and reviewing and editing the manuscript.
- M. Biggerstaff contributed to supervision, validation, and reviewing and editing the manuscript.
- R. K. Borchering contributed to conceptualization, formal analysis, investigation, methodology, project administration, supervision, validation, and reviewing and editing the manuscript.

## Acknowledgements

- The authors thank the state, county, city, and territorial health departments, health care facilities, and public health laboratories that collect and report the surveillance data used in this study.
- The authors also thank CDC surveillance teams for maintaining and supporting NSSP, NREVSS, and related public respiratory virus surveillance platforms.
- L. Y. H. Chan thanks the CDC Steven M. Teutsch Prevention Effectiveness (PE) Fellowship.

## Authors’ information

L. Y. H. Chan, A. Couture, X. Zhao, G. Derado, D. Khan, P. P. Salvatore, B. J. Silk, M. Sheppard, L. A. Grohskopf, C. Reed, A. Budd, K. Reinhart, M. Biggerstaff, and R. K. Borchering are employees of the Centers for Disease Control and Prevention.

## Disclaimer

The conclusions, findings, and opinions expressed by authors contributing to this article do not necessarily reflect the official position of the U.S. Department of Health and Human Services, the Public Health Service, the Centers for Disease Control and Prevention, or the authors’ affiliated institutions.

## Declaration of using large language models in the writing process

During the preparation of this work the authors used ChatGPT (GPT-5.5) in order to enhance the clarity, coherence, and correctness of the writing, and to check for grammatical errors. After using this tool, the authors reviewed and edited the content as needed and take full responsibility for the content of the publication.

## Notes

### Competing Interest Statement

The authors have declared no competing interest.

### Author Declarations

The NSSP ED visit data analyzed during the current study are publicly available through https://data.cdc.gov/Public-Health-Surveillance/NSSP-Emergency-Department-Visit-Trajectories-by-St/rdmq-nq56/about_data. The NREVSS test positivity data analyzed during the current study are publicly available through https://data.cdc.gov/Public-Health-Surveillance/Percent-of-Tests-Positive-for-Viral-Respiratory-Pa/seuz-s2cv/about_data, https://data.cdc.gov/Laboratory-Surveillance/Percent-Positivity-of-COVID-19-Nucleic-Acid-Amplif/gvsb-yw6g/about_data, https://data.cdc.gov/Laboratory-Surveillance/Percent-Positivity-of-Respiratory-Syncytial-Virus-/3cxc-4k8q/about_data, and https://gis.cdc.gov/grasp/fluview/fluportaldashboard.html. All analyses were performed using R version 4.5.2. The R scripts supporting the findings of this study are accessible on GitHub at https://github.com/CDCgov/respiratory_virus-cooccurrence-us. This activity was reviewed by CDC, deemed not research, and was conducted consistent with applicable federal law and CDC policy. See e.g., 45 C.F.R. part 46.102(l)(2), 21 C.F.R. part 56; 42 U.S.C. §241(d); 5 U.S.C. §552a; 44 U.S.C. §3501 et seq.

## References

[1] W. P. Hanage and W. Schaffner, “Burden of Acute Respiratory Infections Caused by Influenza Virus, Respiratory Syncytial Virus, and SARS-CoV-2 with Consideration of Older Adults: A Narrative Review,” Infectious Diseases and Therapy, vol. 14, pp. 5–37, 2025.

[2] Centers for Disease Control and Prevention, “Respiratory Illnesses Data Channel,” 22 May 2026. [Online]. Available: https://www.cdc.gov/respiratory-viruses/data/index.html. [Accessed 28 May 2026].

[3] Centers for Disease Control and Prevention, “NSSP Support During and After the COVID-19 Pandemic,” 12 January 2026. [Online]. Available: https://www.cdc.gov/nssp/php/partnerships/nssp-support-during-after-covid-19-pandemic.html. [Accessed 28 May 2026].

[4] E. B. Rose, A. Wheatley, G. Langley, S. Gerber and A. Haynes, “Respiratory Syncytial Virus Seasonality — United States, 2014–2017,” Morbidity and Mortality Weekly Report, vol. 67, no. 2, p. 71–76, 2018.

[5] J. Chen, D. V. Gokhale, L. R. Carmola, L. Liu, P. Rohani and J. Bahl, “Characterizing potential interaction between respiratory syncytial virus and seasonal influenza in the US,” Epidemics, p. 100850, 2025.

[6] S. J. Olsen, A. K. Winn, A. P. Budd, M. M. Prill, J. Steel, C. M. Midgley, K. Kniss, E. Burns, T. Rowe, A. Foust, G. Jasso, A. Merced-Morales, C. T. Davis, Y. Jang, J. Jones and P. Daly, “Changes in Influenza and Other Respiratory Virus Activity During the COVID-19 Pandemic — United States, 2020–2021,” Morbidity and Mortality Weekly Report, vol. 70, no. 29, p. 1013–1019, 2021.

[7] E. J. Chow, T. M. Uyeki and H. Y. Chu, “The effects of the COVID-19 pandemic on community respiratory virus activity,” Nature Reviews Microbiology, vol. 21, no. 3, pp. 195–210, 2023.

[8] J. A. Spencer, D. P. Shutt, S. K. Moser, H. Clegg, H. J. Wearing, H. Mukundan and C. A. Manore, “Distinguishing viruses responsible for influenza-like illness,” Journal of theoretical biology, vol. 545, p. 111145, 2022.

[9] E. C. Clark, S. Neumann, S. Hopkins, A. Kostopoulos, L. Hagerman and M. Dobbins, “Changes to Public Health Surveillance Methods Due to the COVID-19 Pandemic: Scoping Review,” JMIR Public Health and Surveillance, vol. 10, no. 1, p. e49185, 2024.

[10] M. Moriyama, W. J. Hugentobler and A. Iwasaki, “Seasonality of Respiratory Viral Infections,” Annual Review of Virology, vol. 7, p. 83–101, 2020.

[11] C. Mair, S. Nickbakhsh, R. Reeve, J. McMenamin, A. Reynolds, R. N. Gunson, P. R. Murcia and L. Matthews, “Estimation of temporal covariances in pathogen dynamics using Bayesian multivariate autoregressive models,” PLoS Computational Biology, vol. 15, no. 12, p. e1007492, 2019.

[12] J. Piret and G. Boivin, “Viral Interference between Respiratory Viruses,” Emerging Infectious Diseases, vol. 28, no. 2, p. 273–281, 2022.

[13] A. Wong, L. A. Barrero Guevara, E. Goult, M. Briga, S. C. Kramer, A. Kovacevic, L. Opatowski and M. Domenech de Cellès, “The interactions of SARS-CoV-2 with cocirculating pathogens: Epidemiological implications and current knowledge gaps,” PLoS Pathogens, vol. 19, no. 3, p. e1011167, 2023.

[14] S. C. Kramer, S. Pirikahu, J.-S. Casalegno and M. Domenech de Cellès, “Characterizing the interactions between influenza and respiratory syncytial viruses and their implications for epidemic control,” Nature Communications, vol. 15, no. 1, p. 10066, 2024.

[15] Y. Liu, X. Wang, M. Li, E. Cleary, Z. Cheng, W. Zhang, Y. Shen, H. Yao, J. Han, N. W. Ruktanonchai, A. J. Tatem, S. Lai, Q. Wang and P. Yang, “Interactions of SARS-CoV-2, influenza and respiratory syncytial virus influence epidemic timing and risk,” Communications Medicine, vol. 6, no. 1, p. 259, 2026.

[16] G. Dewey, A. G. Meyer, R. G. Garcia and M. Santillana, “Uncovering the post-pandemic timing of influenza, RSV, and COVID-19 driving seasonal influenza-like illness in the United States: a retrospective ecological study,” The Lancet Regional Health – Americas, vol. 55, p. 101359, 2026.

[17] Centers for Disease Control and Prevention, “NSSP and Health Care Providers,” 12 January 2026. [Online]. Available: https://www.cdc.gov/nssp/hcp/about/index.html. [Accessed 28 May 2026].

[18] Centers for Disease Control and Prevention, “Companion Guide: NSSP ED Data on Respiratory Illness,” 12 January 2026. [Online]. Available: https://www.cdc.gov/nssp/php/onboarding-resources/companion-guide-ed-data-respiratory-illness.html. [Accessed 28 May 2026].

[19] Centers for Disease Control and Prevention, “The National Respiratory and Enteric Virus Surveillance System (NREVSS),” 18 June 2025. [Online]. Available: https://www.cdc.gov/nrevss/php/dashboard/index.html. [Accessed 28 May 2026].

[20] Centers for Disease Control and Prevention, “New Home for NNDSS Weekly and Annual Tables,” 3 March 2026. [Online]. Available: https://www.cdc.gov/nndss/infectious-disease/weekly-and-annual-disease-data-tables.html. [Accessed 28 May 2026].

[21] P. Bühlmann and H. R. Künsch, “Block length selection in the bootstrap for time series,” Computational Statistics & Data Analysis, vol. 31, no. 3, p. 295–310, 1999.

[22] H. Rue, S. Martino and N. Chopin, “Approximate Bayesian Inference for Latent Gaussian models by using Integrated Nested Laplace Approximations,” Journal of the Royal Statistical Society: Series B (Statistical Methodology), vol. 71, no. 2, p. 319–392, 2009.

[23] S. Watanabe, “Asymptotic Equivalence of Bayes Cross Validation and Widely Applicable Information Criterion in Singular Learning Theory,” Journal of Machine Learning Research, vol. 11, p. 3571–3594, 2010.

[24] K. P. Burnham and D. R. Anderson, Model Selection and Multimodel Inference: A Practical Information-Theoretic Approach, 2 ed., New York: Springer, 2002.

[25] L. S. Shapley, “A Value for n-Person Games,” in Contributions to the Theory of Games II, vol. 28, H. W. Kuhn and A. W. Tucker, Eds., Princeton University Press, 1953, p. 307–317.

[26] Centers for Disease Control and Prevention, “Clinical Guidance for RSV Immunizations and Vaccines,” 18 August 2025. [Online]. Available: https://www.cdc.gov/rsv/hcp/vaccine-clinical-guidance/. [Accessed 15 June 2026].

[27] A. Britton, L. E. Roper, C. N. Kotton, D. W. Hutton, K. E. Fleming-Dutra, M. Godfrey, I. R. Ortega-Sanchez, K. R. Broder, H. K. Talbot, S. S. Long, F. P. Havers and M. Melgar, “Use of Respiratory Syncytial Virus Vaccines in Adults Aged ≥60 Years: Updated Recommendations of the Advisory Committee on Immunization Practices — United States, 2024,” Morbidity and Mortality Weekly Report, vol. 73, no. 32, p. 696–702, 2024.

[28] D. L. Moulia, R. Link-Gelles, H. Y. Chu, D. Jamieson, O. Brooks, S. Meyer, E. S. Weintraub, D. K. Shay, M. M. Prill, E. S. Thomas, D. Hutton, I. R. Ortega-Sanchez, A. MacNeil, M. L. McMorrow and J. M. Jon, “Use of Clesrovimab for Prevention of Severe Respiratory Syncytial Virus–Associated Lower Respiratory Tract Infections in Infants: Recommendations of the Advisory Committee on Immunization Practices — United States, 2025,” Morbidity and Mortality Weekly Report, vol. 32, no. 508–514, p. 74, 2025.

[29] B. Schmoele-Thoma, A. M. Zareba, Q. Jiang, M. S. Maddur, R. Danaf, A. Mann, K. Eze, J. Fok-Seang, G. Kabir, A. Catchpole, D. A. Scott, A. C. Gurtman, K. U. Jansen, W. C. Gruber, P. R. Dormitzer and Ke, “Vaccine Efficacy in Adults in a Respiratory Syncytial Virus Challenge Study,” New England Journal of Medicine, vol. 386, no. 25, p. 2377–2386, 2022.

[30] P. Maloney, E. L. Reeves, K. Wielgosz, A. M. Price, K. Natarajan, M. B. DeSilva, K. Dascomb, N. P. Klein, S. Y. Tartof, S. A. Irving, S. J. Grannis, T. C. Ong, Z. A. Weber and J. Schuster, “Interim Estimates of 2025–26 Seasonal Influenza Vaccine Effectiveness — United States, September 2025–February 2026,” Morbidity and Mortality Weekly Report, vol. 75, no. 9, p. 116–123, 2026.

[31] Centers for Disease Control and Prevention, “ACIP Recommendations: COVID-19 Vaccine,” 18 December 2024. [Online]. Available: https://www.cdc.gov/acip-recs/hcp/vaccine-specific/covid-19.html. [Accessed 27 August 2026].

[32] Centers for Disease Control and Prevention, “Interim Clinical Considerations for the Use of Seasonal Influenza Vaccines in the United States,” 1 September 2026. [Online]. Available: https://www.cdc.gov/flu/hcp/vax-summary/seasonal-influenza-vaccines.html. [Accessed 22 September 2026].

[33] V. E. Pitzer, C. Viboud, W. J. Alonso, T. Wilcox, C. J. E. Metcalf, C. A. Steiner, A. K. Haynes and B. T. Grenfell, “Environmental Drivers of the Spatiotemporal Dynamics of Respiratory Syncytial Virus in the United States,” PLOS Pathogens, vol. 11, no. 1, p. e1004591, 2015.

[34] L. J. Thomas, P. Huang, F. Yin, X. Luo, Z. W. Almquist, J. R. Hipp and C. T. Butts, “Spatial heterogeneity can lead to substantial local variations in COVID-19 timing and severity,” Proceedings of the National Academy of Sciences, vol. 117, no. 39, p. 24180–24187, 2020.

[35] A. Couture, M. Biggerstaff, M. Sheppard, A. Budd, A. Kite-Powell and S. E. Morris, “Spatiotemporal transmission of influenza in the US during the 2022/23 season,” Epidemics, vol. 54, p. 100896, 2026.

[36] L. Y. H. Chan, S. Morris, N. Hassell, P. Marcenac, A. Couture, A. Colon, K. Kniss, A. Budd, M. Biggerstaff and R. Borchering, “Understanding spatiotemporal clustering of seasonal influenza in the United States,” BMC Infectious Diseases, vol. 26, no. 1, p. 746, 2026.

[37] Centers for Disease Control and Prevention, “COVID-19 Ensemble Forecasts,” 28 August 2026. [Online]. Available: https://www.cdc.gov/cfa-modeling-and-forecasting/covid19-data-vis/index.html?tab=0. [Accessed 1 September 2026].

[38] Centers for Disease Control and Prevention, “About Flu Forecasting,” 6 May 2024. [Online]. Available: https://www.cdc.gov/flu-forecasting/about/index.html. [Accessed 1 September 2026].

[39] Centers for Disease Control and Prevention, “RSV Ensemble Forecasts,” 6 July 2026. [Online]. Available: https://www.cdc.gov/cfa-modeling-and-forecasting/rsv-data-vis/index.html?tab=0. [Accessed 1 September 2026].

[40] S. C. Kramer, S. Pirikahu, C. Kussmaul, L. Opatowski and M. Domenech de Cellès, “The limitations of non-mechanistic methods for characterizing pathogen-pathogen interactions: A simulation study,” PLOS Computational Biology, vol. 22, no. 8, p. e1013859, 2026.

[41] L. Opatowski, M. Baguelin and R. M. Eggo, “Influenza interaction with cocirculating pathogens and its impact on surveillance, pathogenesis, and epidemic profile: A key role for mathematical modelling,” PLOS Pathogens, vol. 14, no. 2, p. e1006770, 2018.

[42] A. P. Toepfer, R. E. Rutkowski, L. C. Sahni, G. A. Weinberg, M. G. Michaels, R. Selvarangan, M. A. Staat, N. Halasa, J. A. Englund, J. A. Boom, P. G. Szilagyi, J. E. Schuster and E. Schlaudecker, “Clinical Testing for COVID-19, Influenza, and RSV in Hospitalized Youths, 2016-2024,” JAMA Network Open, vol. 8, no. 9, p. e2531499, 2025.

[43] Centers for Disease Control and Prevention, “MMWR Weeks,” 11 June 2026. [Online]. Available: https://ndc.services.cdc.gov/wp-content/uploads/MMWR_week_overview.pdf. [Accessed 11 June 2026].

[44] Centers for Disease Control and Prevention, “Event Codes & Other Surveillance Resources,” 18 May 2026. [Online]. Available: https://ndc.services.cdc.gov/event-codes-other-surveillance-resources/. [Accessed 30 June 2026].

